# Longitudinal multimodal neural and behavioral monitoring in psychiatric disorders

**DOI:** 10.64898/2026.12.10.26369886

**Authors:** Timon Merk, Jeffrey Zhou, Thomas P. Kutcher, Grace Bezold, Will Coon, Mattson Ogg, Rick R. Hanish, Royal Bao, Rahul Hingorani, Han Yi, Vinayak Belavadi, Grace Leslie T. Nitcheu, Zachary Perry, Sarah Soubra, Thomas A. Hamre, Kasra Mansourian, Victoria E. Gobo, Yewen Zhou, Raphael Bechtold, Liza Jivnani, Autumn Hildebrand, Michelle Avendano-Ortega, Nisha Giridharan, Benjamin Y. Hayden, Sarah R. Heilbronner, Nidal Moukaddam, Tomasz M. Frączek, Jeffrey A. Herron, Wayne K. Goodman, Sameer A. Sheth, Nicole R. Provenza

## Abstract

Psychiatric assessments provide only intermittent snapshots of symptoms, limiting their ability to capture fluctuations across time and everyday activities. Sensing-capable deep brain stimulation (DBS) devices enable investigation of neurophysiological signatures of psychiatric states through longitudinal intracranial recordings, but on-device recordings lack behavioral context. We developed the Neuro-Behavioral Monitoring Unit (NBU), a residential-style environment enabling repeated, synchronized high-resolution neural recordings alongside naturalistic behavioral monitoring, wearable sensing, and scalp electroencephalography. Across five NBU visits, we collected 71 hours of synchronized intracranial neural, audio, and video recordings. We integrated NBU recordings with at-home monitoring in the first participant enrolled in a DBS trial for treatment-resistant bipolar depression (NCT06599099). Depressive symptoms remitted over one year (Montgomery–Åsberg Depression Rating Scale: 34 before surgery, 0 at follow-up). Clinical improvement coincided with reduced ventral capsule neural predictability, more regular sleep-wake rhythms, increased low-beta power, and increased sleep spindle center frequency. Lower depressive symptom severity was associated with more time spent in a facial-activity cluster characterized by smiling and laughter during clinical interviews, while estimated vocal arousal declined across NBU visits. These findings demonstrate the utility of multimodal monitoring across timescales and environments for identifying signatures of treatment response.

## Introduction

Psychiatric disorders represent a substantial global burden of disease, with an estimated 1.2 billion people worldwide living with a mental health disorder (Santomauro et al., 2026). Psychiatric symptoms fluctuate across timescales and environments, including changes in sleep, psychomotor activity, speech, social interaction, mood, and cognition (Montgomery and Asberg, 1979; Young et al., 1978). Clinical assessment of psychiatric disorders currently relies primarily on clinician-administered interviews and patient-reported symptoms. However, clinical assessments are time-consuming, require substantial clinical resources, and may be subject to inter-rater variability. Moreover, they provide only sparse snapshots of symptom severity, potentially missing fluctuations in symptoms and behavior that could provide important insights into psychiatric disease states. These limitations are particularly relevant to bipolar disorder, in which fluctuations in mood, activity, sleep, and other behavioral features are central to the clinical presentation and can portend dangerous transitions.

Recent advances in behavioral monitoring have demonstrated the complementary value of objective measures, including wearable sensors and digital behavioral recordings, for tracking symptom-related changes and identifying potential biomarkers of psychiatric disorders (Gomes et al., 2023; Jiang et al., 2021; Kutcher et al., 2026). Studies integrating neuroimaging with behavioral and clinical measures have demonstrated the potential of multimodal approaches to improve symptom characterization and identify clinically relevant psychiatric subtypes (Tozzi et al., 2024). Extending beyond these imaging-based approaches, sensing-enabled deep brain stimulation (DBS) systems provide an opportunity for longitudinal intracranial neural monitoring in patients with severe, treatment-resistant psychiatric disorders, enabling neural activity to be integrated with behavioral measurements during everyday life (Stanslaski et al., 2024). Building on this approach, our group recently showed that the integration of neural and behavioral measures significantly improved decoding of psychiatric symptoms (Merk et al., 2026). Together, these advances highlight the value of integrating neural and behavioral measurements to characterize psychiatric symptoms across timescales and contexts (Mathis and Mathis, 2026).

Despite the opportunities afforded by sensing-enabled DBS, chronic at-home neural recordings generally provide limited temporal resolution and behavioral context, whereas high-resolution video and neural recordings acquired during brief clinical visits capture only a restricted range of behaviors. Consequently, it remains difficult to determine how neural signatures observed during brief assessments relate to ongoing behavior, social interactions, and sleep, or how neural-behavioral relationships evolve over the course of treatment. A recording environment that combines extended, high-resolution intracranial recordings with synchronized deep behavioral measurements could bridge this gap, enabling neural activity to be interpreted within naturalistic behavioral contexts and tracked longitudinally across repeated visits.

We therefore introduce the Neuro-Behavioral Monitoring Unit (NBU), a residential-style recording environment designed to support repeated, high-resolution intracranial neural and multimodal behavioral monitoring during waking activities and sleep. We integrate NBU recordings with chronic at-home neural and wearable monitoring and standardized clinical assessments to establish a framework spanning complementary temporal resolutions and behavioral contexts. We demonstrate this approach in the first participant enrolled in a clinical trial of DBS for treatment-resistant bipolar depression (TRBD; NCT06599099). Over the course of treatment, we characterize changes in intracranial neural physiology, wearable-derived activity rhythms, facial expressions, speech-derived features, resting-state neural spectral activity, and sleep physiology. Together, these observations highlight the feasibility of linking naturalistic, high-resolution recordings with longitudinal clinical and behavioral changes, providing a foundation for identifying neural and behavioral signatures that could ultimately inform personalized neuromodulation therapies.

## Results

### Neural and multimodal behavioral monitoring in different environments

We established a multimodal monitoring framework to capture neural activity, behavioral features, and psychiatric symptom variations across different recording environments and timescales. We applied this framework to data collected from our first participant in an ongoing clinical trial investigating DBS for treatment-resistant bipolar depression (TRBD; NCT06599099). We implanted a sensing-enabled DBS system (Medtronic Percept RC) in an eligible patient (female, patient demographics are displayed in Supplementary Table 1) in the bilateral ventral capsule (VC, anatomical localizations shown in Supplementary Figure 1). To characterize longitudinal fluctuations during everyday life, we acquired chronic neural recordings from the implanted DBS device alongside behavioral measurements obtained using a wearable smart ring. These recordings provided continuous estimates of behavior, including daytime activity (Figure 1a) and nighttime sleep (Figure 1b). During repeated in-clinic visits, we obtained standardized psychiatric symptom ratings alongside high-resolution neural recordings and clinical interview video and audio recordings (Figure 1c). This approach enabled us to extract high-resolution behavioral features, including changes in facial expressions during psychiatric assessments. In addition, we established the Neuro-Behavioral Monitoring Unit (NBU) as an apartment-style environment designed for multi-day, high-resolution multimodal monitoring. Within the NBU we recorded high-resolution neural signals synchronized with video, audio, and wearable-derived behavioral measures during both daytime (Figure 1d) and nighttime (Figure 1e). Over the course of the patient’s treatment, we acquired multimodal neuro-behavioral recordings across all three environments. Over 387 days, we conducted 16 clinical interview visits and seven NBU visits. We collected 76.74 hours of high-resolution neural time-domain recordings across five NBU visits (Figure 1f). During this period, the participant underwent DBS surgery and stimulation activation, followed by repeated assessments spanning substantial improvement in depressive symptom severity. This longitudinal clinical trajectory provided an opportunity to examine whether changes in neural and behavioral measurements could be detected across complementary recording environments as the participant’s depressive symptoms improved to remission.

**Figure 1.**
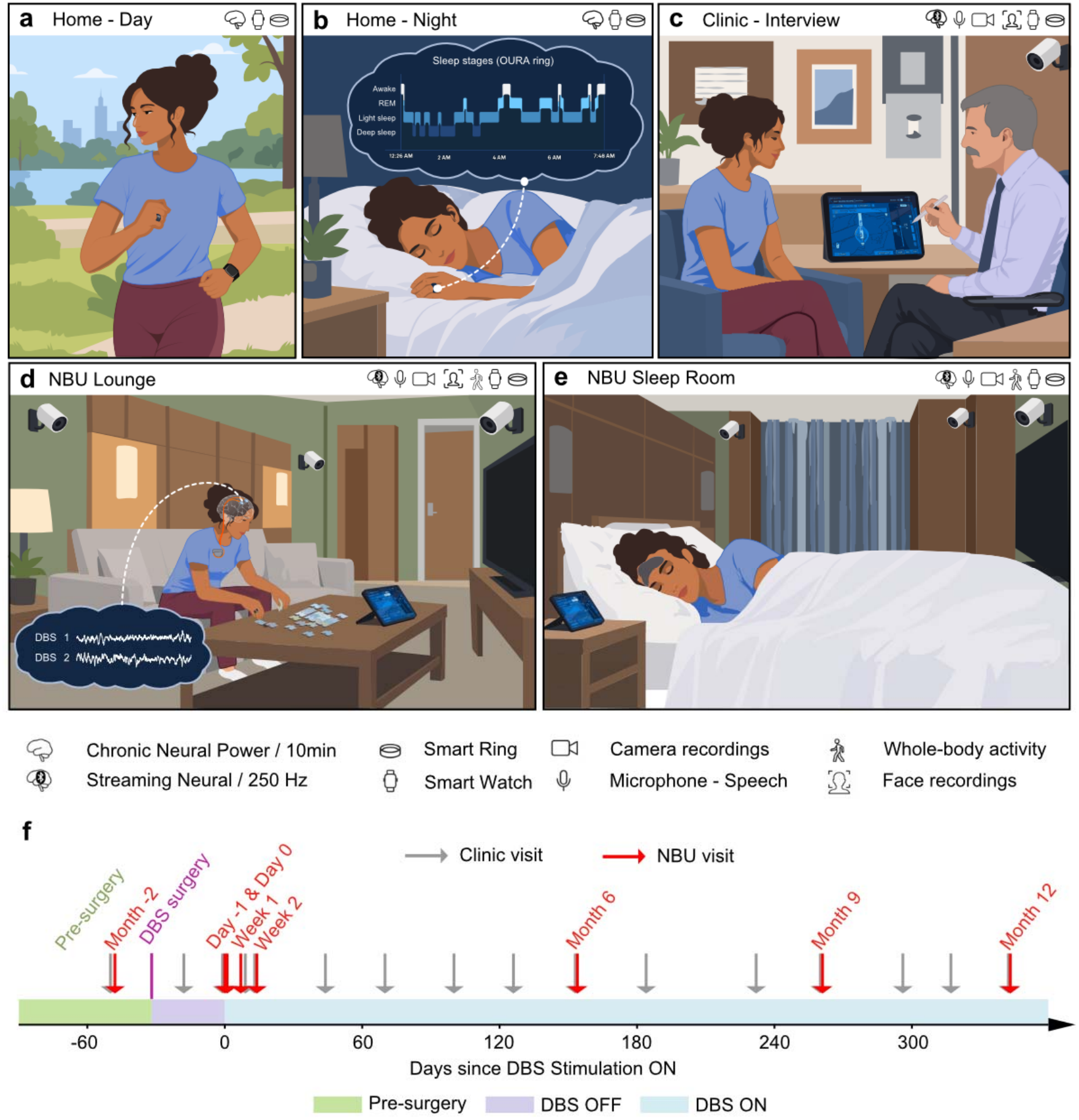
Multimodal neural and behavioral monitoring in a treatment-resistant bipolar depression (TRBD) patient. Neural and behavioral recording methods used at home, in the clinic, and in the Neuro-Behavioral Monitoring Unit (NBU). Chronic at-home (a) day and (b) night recordings including wearables and low-temporal resolution neural recordings from the DBS system. (c) Clinical visit recordings during psychiatric clinical interviews and DBS programming including camera recordings for capturing speech and facial movements along with full bandwidth intracranial neural recordings. NBU recordings including continuous high-resolution neural and behavioral monitoring in the (d) lounge during the day and (e) sleep room at night with EEG sleep staging. (f) Longitudinal study timeline of the TRBD patient including behavioral monitoring, in-clinic and NBU visits during presurgical and postsurgical DBS stimulation OFF and ON conditions. Clinic visits (gray) and NBU visits (red) are marked relative to the NBU visit Day 0 where DBS stimulation was turned ON for the first time.

### Longitudinal chronic neural and behavioral markers reflect clinical depression severity

Depressive episodes predominate in individuals with bipolar depression, but manic or mixed states also pose heightened risk in terms of reckless behavior and self-harm. Hence our data collection efforts focused on features relevant to these states. Using the data collected while the patient was at home, we examined whether changes in chronic neural activity, sleep, and physical activity during everyday life tracked fluctuations in psychiatric symptoms over time. We longitudinally assessed psychiatric symptom severity using clinician-rated Montgomery–Åsberg Depression Rating Scale (MADRS) and Young Mania Rating Scale (YMRS) scores (n=21 assessments) in addition to self-reported Patient Health Questionnaire-8 (PHQ-8) and Altman Self-Rating Mania Scale (ASRM) ratings (n=79 assessments). Medication changes occurred before and after DBS activation (Supplementary Table 2). Notably, over the course of treatment depressive symptom severity had decreased substantially. At year 1 the participant was in remission and was not taking antidepressants (MADRS initial pre-DBS: 34, Year 1: 0, Figure 2a-b). To enable longitudinal monitoring, we developed an automated data ingestion, storage, and processing pipeline for chronic neural and wearable recordings, as previously described (Chamarthi et al., 2026). Using a smart ring (Oura Ring 4), we continuously monitored behavioral measures, including physical activity quantified as metabolic equivalents (METs) at one-minute resolution (Figure 2c) and nighttime sleep characteristics.

**Figure 2.**
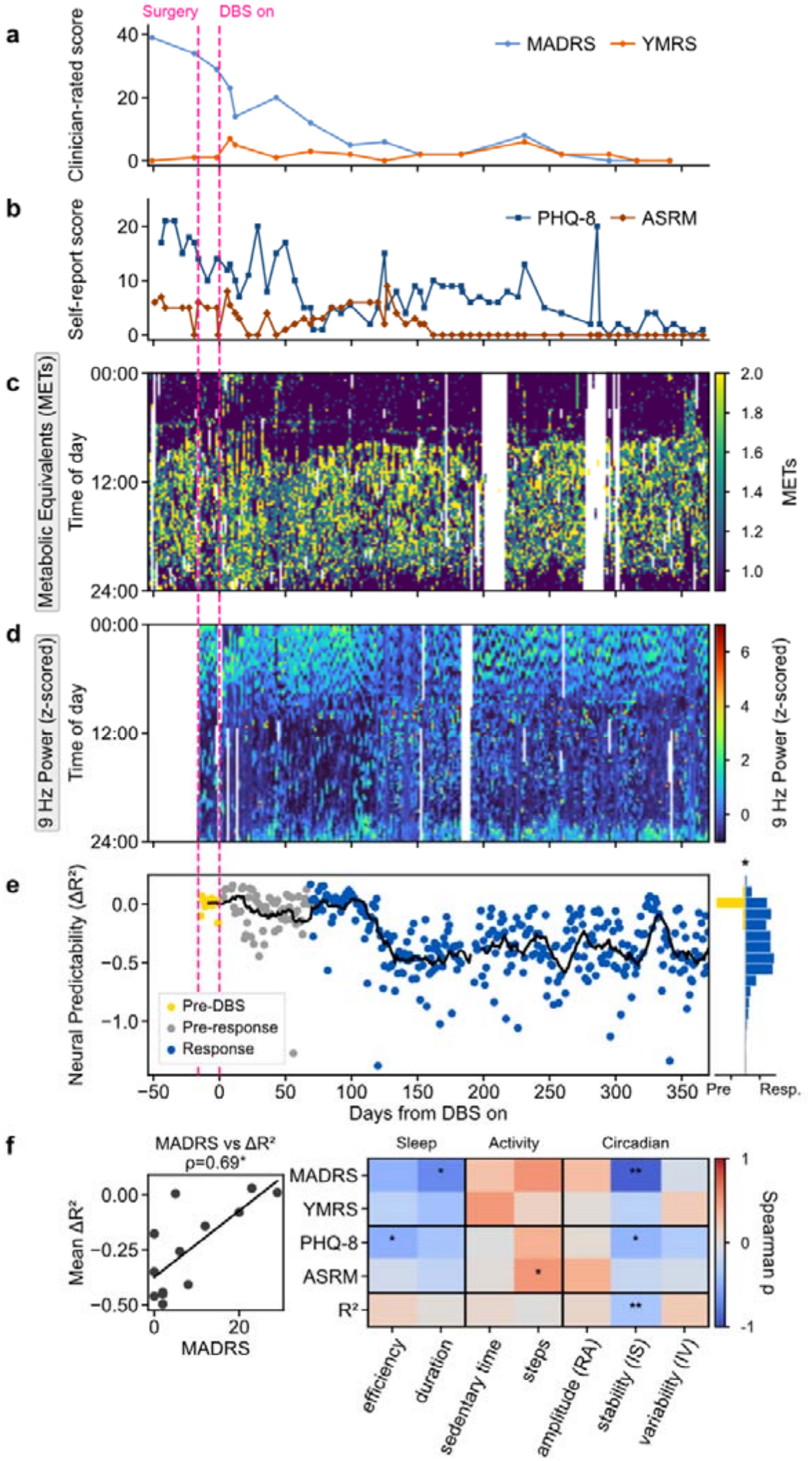
Longitudinal chronic neural and behavioral markers reflect clinical depression severity. (a) Montgomery–Åsberg Depression Rating Scale (MADRS) and Young Mania Rating Scale (YMRS) symptom fluctuations relative to DBS surgery and DBS stimulation (*n*=21). (b) Patient Health Questionnaire – 8 (PHQ-8) and Altman Self-Rating Mania Scale (ASRM) symptom fluctuations relative to DBS surgery and DBS stimulation (*n*=79). (c) Continuous wearable-derived physical activity (metabolic equivalents; METs) across the study period. (d) Chronic home recordings of right-hemisphere narrow-band 9-Hz VC neural power demonstrating progressive alterations following DBS therapy. (e) We used the R² of a moving-window autoregressive model to quantify neural predictability (Provenza et al., 2024; Zhou et al., 2026) and found significantly lower right-hemisphere predictability during the clinical-response period than before DBS activation (using the standard ≥50% reduction in MADRS score as the response threshold). (f) Left: Significant positive correlation between MADRS and R^2^ autoregressive neural predictability. Right: Behavioral sleep, activity and circadian wearable feature correlations with clinical depression and mania scores (MADRS, YMRS) and R^2^ autoregressive neural predictability. RA – Relative Amplitude, IS – Interdaily Stability, IV – Intradaily Variability. Results for left hemisphere recordings are displayed in Supplementary Figure 2. Statistical comparisons, sample sizes and effect sizes are displayed for all measures in Supplementary Table 3.

In parallel, we acquired chronic neural recordings using the Medtronic Percept Timeline recordings, which computed average local field potential (LFP) power in a predefined 8.79 ± 5 Hz frequency band within 10-minute intervals (Figure 2d). We selected this recording band, spanning the high-theta to low-alpha range, based on previous neural predictability findings in patients with obsessive-compulsive disorder (Provenza et al., 2024; Zhou et al., 2026). To characterize longitudinal changes in neural signal dynamics, we quantified neural predictability using a first-order autoregressive model (AR(1)), as previously described (Provenza et al., 2024). We observed lower right-hemisphere neural predictability (R²) during the clinical-response period, which we defined by a ≥50% reduction in MADRS score from the presurgical baseline (Leucht et al., 2017) (Figure 2e). Specifically, the change in right-hemisphere neural predictability (ΔR²) was significantly lower during the treatment-response period compared with the pre-DBS period (pre-DBS: 0.00 ± 0.061, response: −0.29 ± 0.28, permutation test *p*=0.021). However, we did not observe a significant change in the left hemisphere (pre-DBS: 0.00 ± 0.086, response: −0.093 ± 0.20, permutation test *p*=0.29; Supplementary Figure 2), potentially indicating functional lateralization as we also observed in larger OCD cohorts (although with opposite laterality). Neural predictability was also positively correlated with clinician-rated depressive symptom severity (MADRS: Spearman’s ρ=0.69, permutation test FDR-adjusted *p*=0.026) and self-reported mania symptoms (ASRM: ρ=0.42, permutation test FDR-adjusted *p*=0.015).

We further examined associations of neural predictability and symptom ratings with wearable-derived sleep and activity measures, including three MET-based activity rhythm metrics: interdaily stability, intradaily variability, and relative amplitude (Methods). Notably, neural predictability was negatively correlated with interdaily stability (ρ=−0.34, permutation test FDR-adjusted *p*=0.0063). In addition, clinician-rated depressive symptom severity (MADRS) was negatively correlated with sleep duration (ρ=−0.70, permutation test FDR-adjusted *p*=0.042) and interdaily activity stability (ρ=−0.91, permutation test FDR-adjusted *p*=0.0042), while self-reported mania symptoms (ASRM) were positively correlated with daily step count (ρ=0.51, permutation test FDR-adjusted *p*=0.011). The complete wearable, neural, and clinical associations are displayed in Supplementary Table 3. Together, these findings demonstrate that longitudinal changes in depression severity were accompanied by changes in chronic VC neural dynamics and wearable-derived behavioral rhythms. Specifically, reduced right VC neural predictability and greater regularity of daily activity were associated with lower depressive symptom severity. These observations extend our previous investigations of chronic neural predictability in OCD to a participant with TRBD and illustrate how complementary neural and behavioral measures can characterize longitudinal symptom trajectories.

### Resting-state neural and behavioral changes during clinical interviews

Whereas chronic at-home monitoring captured longitudinal changes in neural and behavioral signals, repeated clinical assessments allowed us to examine whether short-duration neural and facial-expression measures varied with depressive symptom severity. Across clinical visits we quantified neural and behavioral markers of clinical response, combining video recordings of psychiatric interviews with resting-state neural recordings acquired either in the psychiatry clinic or in the NBU. For resting-state recordings (*n*=12 visits including neural data), we computed neural power spectra for the left and right hemispheres (Figure 3a-b, Supplementary Figure 3), parameterized spectral aperiodic components including offset and exponent (Donoghue et al., 2020), and calculated oscillatory power after removing the aperiodic component within canonical frequency bands: delta (1–4 Hz), theta (4–8 Hz), alpha (8–15 Hz), low beta (15–20 Hz), high beta (20–30 Hz) and low gamma (30–50 Hz). We grouped clinical visits into non-responder (*n*=3) and responder (*n*=9) visits based on the ≥50% reduction in MADRS scores relative to baseline (Leucht et al., 2017). We then compared oscillatory power across frequency bands and aperiodic spectral components between non-responder and responder visits (Supplementary Figure 4, Supplementary Table 4). We identified a significant increase in the right-hemisphere aperiodic offset during responder visits (non-responder: 0.90 ± 0.10, responder: 1.45 ± 0.20, permutation test FDR-adjusted *p*=0.048, Figure 3c), and, in line with prior research highlighting beta as a potential biomarker for depression (Alagapan et al., 2023), right-hemisphere low beta power also increased during responder visits (non-responder: 19.04 ± 13.15, responder: 58.56 ± 30.43, permutation test FDR-adjusted *p*=0.048, Figure 3d). These findings identify aperiodic offset and low beta power as candidate resting-state biomarkers of clinical improvement not only in the sub-callosal cingulate in TRD but also in the ventral capsule in TRBD.

**Figure 3.**
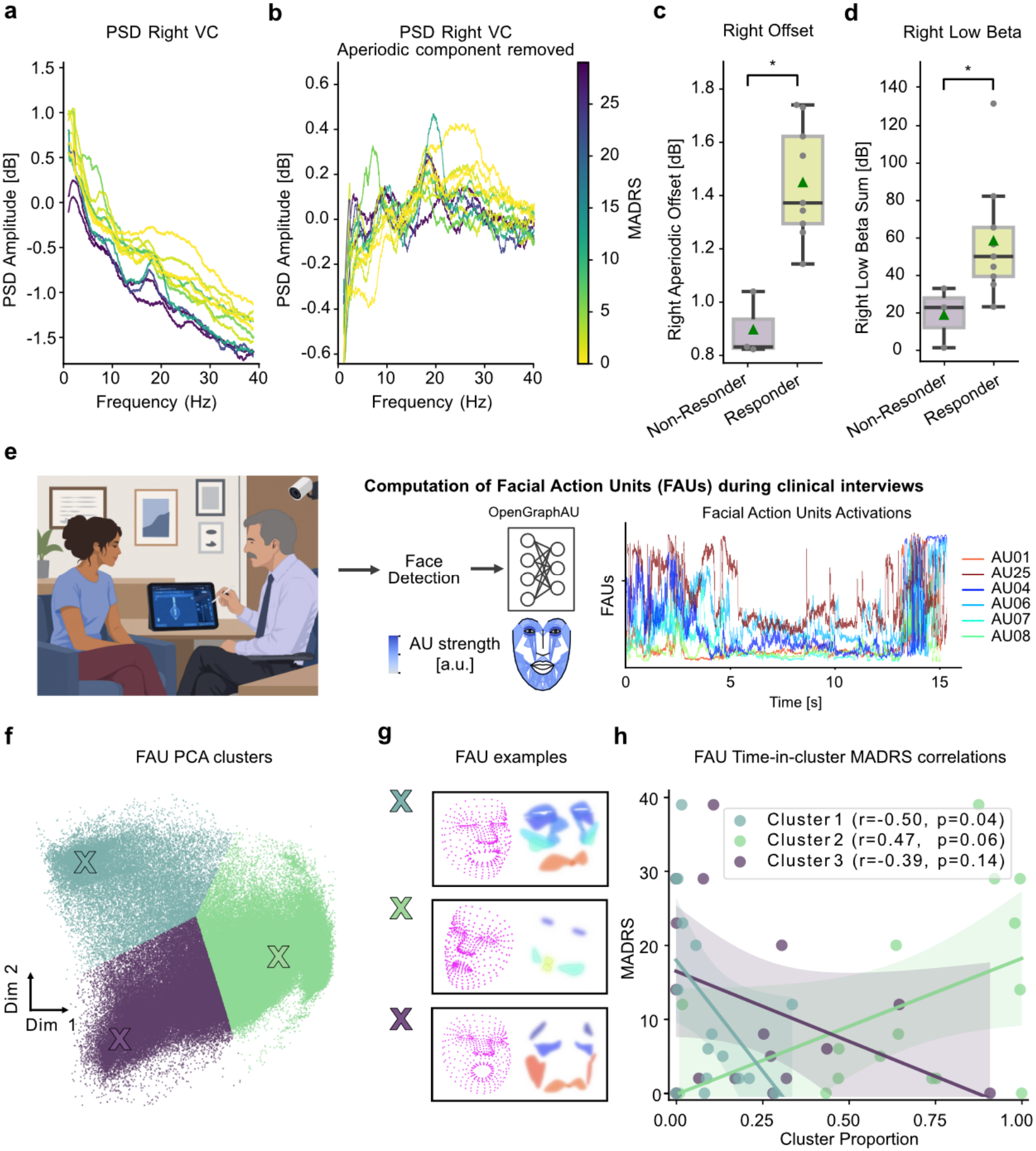
In-clinic behavioral and neural signatures of longitudinal depression improvement. Resting-state power spectral density (PSD), recorded from the right VC DBS target, color-coded by MADRS symptom scores for (a) raw and (b) aperiodic-component-removed power spectra. (c) Right VC aperiodic offset and (d) right VC low beta separated for non-responder (*n*=3) and responder (*n*=9) visits. The center line of the box indicates the median, the green triangle the mean, the bottom and top edges of the box indicate the 25th and 75th percentiles, respectively. The top black line with a single asterisk shows statistically significant differences between two conditions after two-sided permutation testing corrected for multiple-comparison tests (\**p*<0.05). Statistical comparisons, sample sizes and effect sizes are displayed for all neural features in Supplementary Table 4. (e) Facial expression analysis during clinical interviews. Facial action units (FAUs) were extracted per frame using OpenGraphAU (Luo et al., 2022). (f) Frame-level FAU measurements projected onto the first two principal components and colored by k-means cluster. (g) Clusters broadly correspond to smile (blue), passive listening (green) and engaged speech (purple). (h) Regression plots showing relations between the percentage of time spent in each cluster during each clinical visit and MADRS depression severity (*n*=16 clinical visits including video recordings).

In addition to neural features, we investigated whether facial expressions recorded during psychiatric interviews *(n*=16 visits including behavioral recordings) could provide behavioral clinical response markers since clinicians routinely consider facial expressions and affect when assessing psychiatric symptom severity (Fontenelle, 2026; Snyderman and Rovner, 2009). We extracted facial action units (FAUs) from video recordings during clinical interviews (Luo et al., 2022) (Figure 3e, Methods). We projected the extracted FAUs into a two-dimensional space using principal component analysis (PCA) and applied k-means clustering to identify distinct patterns of facial activity. Based on manual inspection, we identified three interpretable behavioral clusters: Cluster 1, characterized by smiling and laughing; Cluster 2, characterized by passive listening and limited facial movement; and Cluster 3, showing animated facial activity during engaged speech (clusters and frame-wise annotations are shown in Figure 3f-g). For each clinical interview we then computed the proportion of time spent in each cluster and examined its relationship with depressive symptom severity. We identified a significant correlation between MADRS scores and the proportion of time spent in Cluster 1 (R=−0.50, two-sided Pearson correlation test *p*=0.04, Figure 3h). This finding shows that automated facial-action-unit analysis can capture changes in expressive behavior during repeated psychiatric interviews. In this participant, lower depressive symptom severity was associated with greater representation of a facial-activity cluster characterized by smiling and laughter.

### Symptom states in naturalistic neuro-behavioral recordings

Although chronic at-home monitoring characterized longitudinal neural and behavioral changes and clinical visits provided standardized assessments of symptom severity, neither environment enabled extended, high-resolution intracranial recordings synchronized with naturalistic behavioral measures. We therefore established the Neuro-Behavioral Monitoring Unit (NBU), an apartment-style recording environment designed to capture neural activity alongside continuous video, audio, wearable, and scalp EEG measurements during naturalistic waking activities and sleep. By repeating these recordings across the treatment course, the NBU enabled high-resolution investigation of neural and behavioral states at multiple levels of clinical symptom severity. The environment consists of separate lounge and sleep rooms, each equipped with six stationary cameras and two microphones (Figure 4a-b). Inspired by the concept of the Epilepsy Monitoring Unit (EMU), we designed the NBU to accommodate patients for prolonged, multi-day visits. Compared with conventional EMU monitoring, the NBU gives the patient more freedom to engage in everyday activities during recordings. Chronic DBS sensing also enables repeated recordings across visits to track neural changes as symptoms fluctuate over the course of the trial. We streamed neural time-domain signals from the Medtronic Percept system at a sampling frequency of 250 Hz and computed neural power spectral density (PSD) in non-overlapping 10-second windows across daytime and nighttime (Figure 4c, left hemisphere shown in Supplementary Figure 5). During the first NBU visit, we acquired neural recordings in the stimulation OFF condition (Day −1), followed by the transition to stimulation ON (Day 0). Within visits, a psychiatrist adjusted DBS stimulation settings (Supplementary Figure 5), which led to changes in the stimulation parameters (Supplementary Figure 5) and recording configurations (Supplementary Figure 6). We acquired an average of 15.35 ± 1.75 hours of high temporal resolution neural recordings within NBU visits (total 76.74 hours) after DBS implantation. Implant charging and streaming interruptions during early visits resulted in gaps in the neural recordings (Figure 4c). During each visit, we also recorded naturalistic behaviors, including social interactions with research staff, eating and drinking, resting, sleep, clinical interviews, and structured research tasks (Figure 4d). We obtained forehead EEG for sleep staging, and wearable-derived metabolic activity using a smart ring (Oura Ring) and continuous audio and video recordings in both rooms for quantifying patient activity and speech. We further developed automated methods for extracting high-resolution behavioral features, including speech quality assessment and patient speech diarization (Ogg et al., 2025).

**Figure 4.**
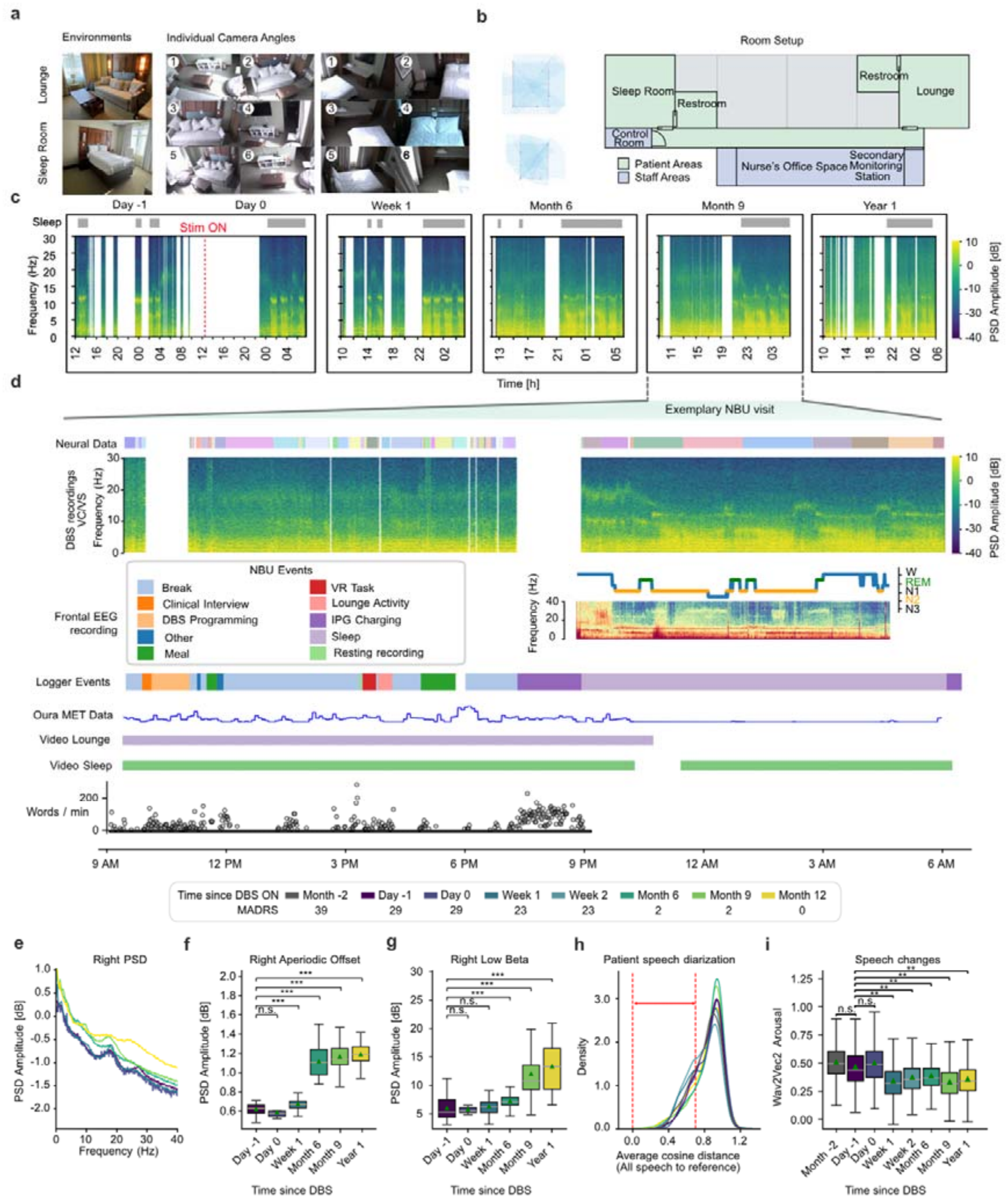
Multimodal Characterization of High-Resolution Neural and Behavioral States Across Depression Severity Changes. (a) Neuro-Behavioral Monitoring Unit (NBU) setup including sleep and lounge rooms each equipped with six cameras and two microphones. (b) NBU Lounge and Sleep room camera angles (left) and (right) room setup. (c) Time-frequency plots recorded across NBU visits. The first visit includes one day with DBS stimulation OFF (Day −1), and the change with stimulation ON marked by a red line (Day 0). Sleep periods are marked throughout every NBU stay in gray. (d) Example recording modalities during an NBU visit. Continuous neural streamed recordings were synchronized with structured event annotations, EEG headband, wearable activity monitoring, video recordings and speech activity. (e) Average right VC neural power spectra recorded during each NBU visit. Distributions of (f) aperiodic offset and (g) low beta activity extracted from right hemisphere neural activity during waking activities in the NBU. Each observation is the median of the feature values computed from 10-second segments within a 5-minute window. Statistical comparisons, sample sizes and effect sizes are displayed for all neural features in Supplementary Table 5. (h) Distribution of patient speech embeddings across visits quantified by cosine distance to patient speech references. (i) Wav2Vec2-derived arousal estimated for each patient speech utterance across NBU visits. Each sample is the median in 5 min windows. Statistical comparisons, sample sizes and effect sizes are displayed for valence, arousal and dominance in Supplementary Table 6. Boxplots in panels f, g, and i summarize the following distributions: The center line of the box indicates the median, the green triangle the mean, and the bottom and top edges of the box indicate the 25th and 75th percentiles, respectively. The top black line shows statistically significant differences compared to the baseline conditions (Day −1) after two-sided permutation testing (n.s. for not significant, \**p*<0.05, \*\**p*<0.01, \*\*\**p*<0.001) after correction of multiple-comparisons testing.

Across NBU visits, we observed distinct neural power spectral changes (Figure 4e, Supplementary Figure 7). Consistent with the resting-state recordings obtained during clinical visits (Figure 3c-d), we identified longitudinal changes in right VC aperiodic offset and low beta power, coinciding with NBU visits with reduced depression symptom severity. Specifically, right VC aperiodic offset significantly increased across visits (FDR-adjusted permutation test 5-minute median values compared to baseline visit Day −1; Day 0: *p*=0.192; Week 1 to Year 1 all *p*<0.001, Figure 4f). Right VC low beta power also increased significantly across NBU visits (permutation test FDR-adjusted 5-minute median values compared to baseline visit Day −1; Day 0: *p*=0.850; Week 1: *p*=0.309; Month 6 to Year 1 all *p*<0.001; Figure 4g). Changes across computed frequency-bands and aperiodic components are shown in Supplementary Figure 8 and Supplementary Table 5. To assess whether adjustments in DBS recording and stimulation settings could explain the observed increase in neural features, we examined changes in right aperiodic offset and low beta power before and after programming within each NBU visit. Neither feature significantly increased following programming adjustments during any visit (Supplementary Figure 9). Furthermore, the observed changes in neural features were present across recording configurations (Supplementary Figure 10).

To complement the neural activity analysis, we assessed changes in the patient’s speech behavior using an automated speech diarization pipeline. We used speaker diarization to identify speech turns and classified a turn as the participant’s speech if its mean embedding cosine distance from five reference utterances was below 0.7 (Figure 4h, Methods). We identified 10,721 patient speech utterances across NBU visits (1,340 ± 388 per visit). Using the identified patient speech, we computed vocal emotional estimates with a pretrained Wav2Vec2 acoustic speech model (Wagner et al., 2023). We observed a pronounced reduction in estimated arousal across visits (Figure 4i), accompanied by a similar trend in valence and smaller changes in dominance (Supplementary Figure 11, Supplementary Table 6). Together, these findings demonstrate the unique value of extended, high-resolution neural and behavioral monitoring made possible by the NBU. Using synchronized high-resolution intracranial and behavioral recordings during everyday activities in the NBU, we observed changes in both neural activity and patient behavior across visits as depressive symptoms improved. These findings highlight the value of extended monitoring in a naturalistic setting for identifying candidate neural and behavioral markers of treatment response.

### Sleep spindle frequency increases with depression treatment response

Beyond neural and behavioral activity during wakefulness, the NBU enabled simultaneous intracranial and scalp EEG recordings during sleep, providing an opportunity to investigate longitudinal changes in sleep physiology when clinical symptoms improved. Across five nights in the NBU we simultaneously recorded bilateral frontal EEG activity using a CGX forehead patch and streamed bilateral DBS-LFP activity from the VC target (Figure 5a). We predicted sleep stages from the EEG recordings with a publicly available and validated algorithm designed for forehead EEG devices (Coon et al., 2025). Overall, the patient had a mean sleep duration of 5.67 ± 1.28 hours (sleep-stage individual durations are displayed in Supplementary Table 7). We detected sleep spindles during NREM sleep stages (N2 and N3) in the frontal EEG and DBS-LFP recordings and computed multiple sleep spindle features (Methods, Figure 5b-c). We noticed a gradual frequency shift in the sigma band (10-16 Hz) peak during the NREM sleep stage aligned to clinical response (Figure 5d, sleep-stage power spectra are visualized in Supplementary Figure 12). Following this observation, we compared sleep spindle frequencies across NBU visits to the pre-DBS baseline “Day −1” visit and detected a significant increase in sleep spindle frequency after the patient responded to DBS therapy (≥50% MADRS reduction). We observed this shift bilaterally in both the VC DBS-LFP and EEG recordings, with significant increases in sleep spindle frequencies at responder visits months 6, 9, and year 1 in the bilateral EEG (permutation test 5-minute median sleep spindle frequency comparison to Day −1 baseline visit: all *p*<0.002) and VC DBS-LFP (permutation test 5-minute median sleep spindle frequency comparison to Day −1 baseline visit: left VC all *p*<0.003, right VC months 6 and 9 *p*<0.001; Figure 5e-f, Supplementary Table 8). In comparison, sleep spindle density remained within an expected range of 0-3 spindles per minute during NREM sleep and did not show a response-related increase (Supplementary Figure 13, Supplementary Table 9).

**Figure 5.**
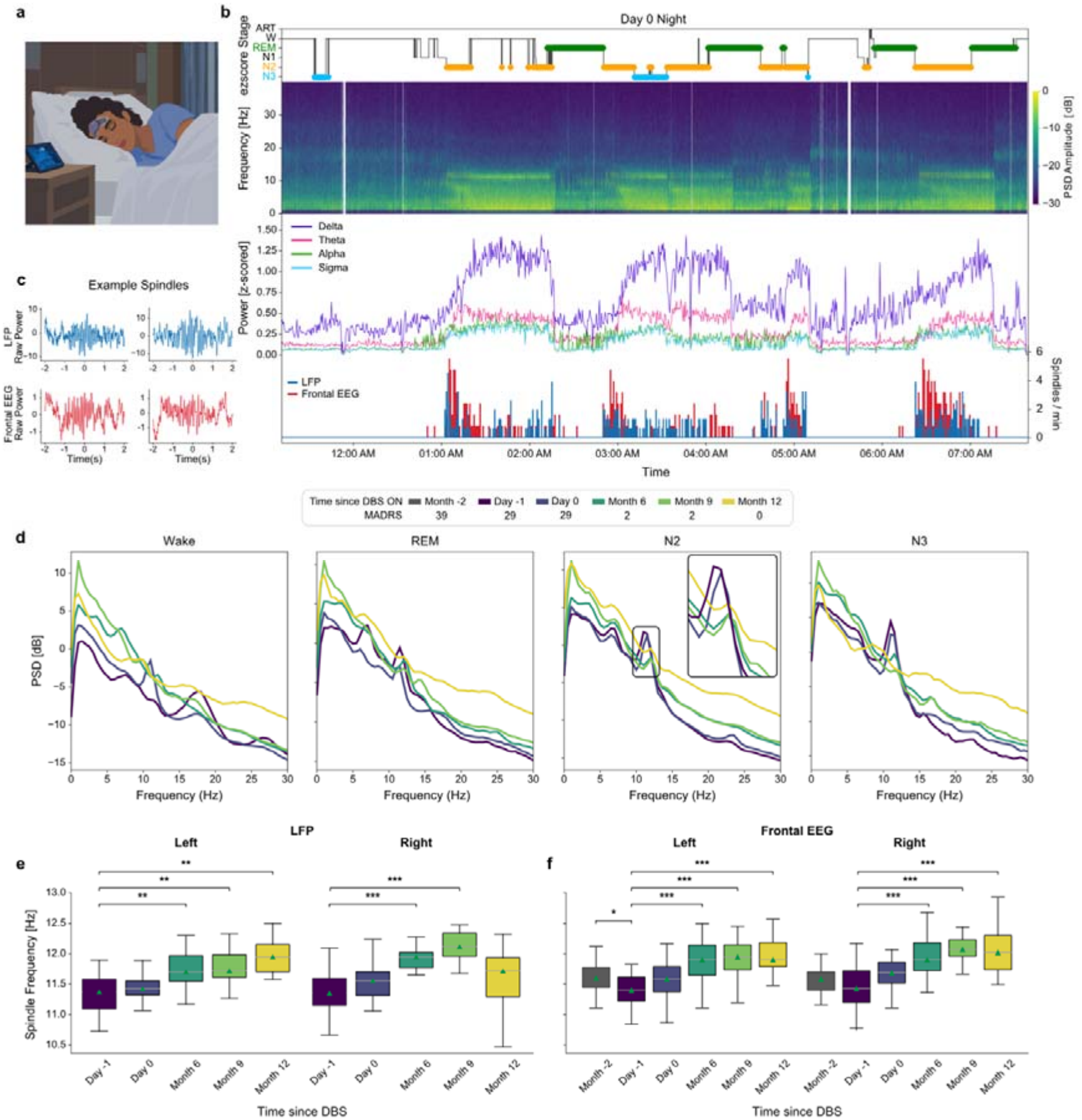
Neural and behavioral monitoring reveals progressive changes to sleep physiology following effective DBS. (a) Illustration of simultaneous bilateral DBS-LFP recordings and CGX EEG-patch monitoring at the NBU during sleep. (b) Example overnight recording showing the sleep stage hypnogram, spectrogram of right VC-recorded neural activity, corresponding spectral power (delta, theta, alpha, sigma) per 10-second window, and detected sleep spindle density throughout the night. (c) Example sleep spindle events recorded from DBS VC LFP recordings and scalp EEG. (d) Mean right hemisphere neural power spectra during Wake, REM, N2, and N3 sleep stages across NBU visits. Significant longitudinal shifts in spindle frequency were measured from (e) bilateral implanted DBS-LFP recordings and (f) EEG patch across NBU visits. Each sample is the median sleep spindle frequency in a 5 min recording window. Sleep duration statistics are displayed in Supplementary Table 7. Statistical comparisons, sample sizes and effect sizes are displayed for sleep spindle frequency in Supplementary Table 8 and for sleep spindle density in Supplementary Table 9. Boxplots in panels e and f summarize the following distributions: The center line of the box indicates the median, the green triangle the mean, and the bottom and top edges of the box indicate the 25th and 75th percentiles, respectively. The top black line shows statistically significant differences compared to the baseline visit (Day −1) using two-sided permutation testing (n.s. for not significant, \**p*<0.05, \*\**p*<0.01, \*\*\**p*<0.001) after correction for multiple-comparison testing.

To investigate potential confounding factors that could contribute to the observed association between sleep spindle frequency and MADRS symptom severity, we used a linear mixed-effects model. The model included N2-N3 sleep stage composition, sleep efficiency, total sleep duration, time since DBS activation, DBS stimulation parameters, and MADRS scores as fixed effects, with NBU visit as a random intercept. Among these effects, only MADRS score and time since stimulation significantly predicted sleep spindle frequency (Supplementary Figure 14). Together, these findings demonstrate that repeated high-resolution sleep recordings in the NBU can capture longitudinal changes in sleep-related neural activity across both intracranial and scalp EEG measurements. The convergent increase in spindle center frequency provides a promising candidate physiological signature associated with clinical improvement.

## Discussion

### From Clinical Snapshots to Continuous Neuro-Behavioral Monitoring

In this study, we established a multimodal neuro-behavioral monitoring framework integrating chronic at-home recordings, standardized clinical assessments, and repeated high-resolution recordings in the NBU. Each environment provided complementary information about neural and behavioral changes accompanying clinical improvement during DBS for treatment-resistant bipolar depression. Chronic neural and wearable recordings captured longitudinal fluctuations in intracranial VC neural predictability and daily activity rhythms, while clinical interviews enabled characterization of resting-state neural activity and facial expressions in relation to standardized symptom assessments. The NBU extended these approaches by enabling synchronized intracranial neural and behavioral monitoring during prolonged periods of ethologically relevant behavior and sleep, repeated across the treatment course. Within this environment, we observed longitudinal changes in neural spectral activity, speech-derived features, and sleep spindle physiology, including a concurrent increase in spindle center frequency across intracranial and scalp EEG recordings. These observations illustrate the value of integrating measurements across environments and timescales to characterize changes in neural and behavioral states during psychiatric treatment. Given the dynamic relationship between neural activity, behavior, and symptom expression, this framework may extend beyond bipolar depression to support more comprehensive symptom characterization across neurological and psychiatric conditions.

### Neural predictability as a candidate depression biomarker

The reduction in ventral capsule (VC) neural predictability observed in this participant with treatment-resistant bipolar depression (TRBD) is consistent with our previous findings in obsessive-compulsive disorder (OCD), suggesting that the predictive value with clinical improvement may not be limited to OCD (Provenza et al., 2024; Zhou et al., 2026). In this participant, the association was statistically significant in the right hemisphere but not in the left (Figure 2, Supplementary Figure 2). The timing also differed: the reduction in predictability followed clinical improvement, whereas in our OCD studies it tended to precede symptom improvement (Zhou et al., 2026).

We further examined how neural predictability related to daily activity rhythms using concurrent neural and wearable recordings. Surprisingly, neural predictability was significantly lower when daily activity rhythms were more regular, as measured by interdaily stability. The two measures also tracked depression severity. During periods of greater depression severity, neural activity was more predictable, and daily activity rhythms were less regular (Figure 2f). These findings suggest that neural predictability and interdaily stability of metabolic activity may provide complementary information about symptom severity if validated in larger cohorts.

### Behavioral correlates of clinical response to DBS

During clinical interviews, the participant spent a greater proportion of time in a facial activity cluster characterized by smiling and laughter when depressive symptoms were less severe. We pooled frame-by-frame facial action unit (FAU) measurements across interviews and grouped them into clusters representing distinct facial activity patterns. For each interview, we calculated the proportion of time the participant spent in each cluster. After clinical response, the patient spent more time in a facial activity cluster related to smiling (Figure 3h). This observation is consistent with previous studies (Jiang et al., 2021; Jung et al., 2023) suggesting that dynamic patterns of facial activity during clinical interviews may provide objective measures of depression severity. Changes in facial expression during routine clinical interviews may, therefore, complement clinical ratings when tracking depression severity over time. We also analyzed the participant’s speech during everyday activities in the NBU. Across NBU visits, we recorded more than 10,000 patient speech utterances and identified robust changes in speech-derived arousal accompanying clinical improvement. At baseline, the patient reported elevated energy (without signs of mania) and high inner tension on the MADRS. As depressive symptoms improved, speech-derived arousal also declined, consistent with a gradual normalization of the patient’s energy level. Together, these findings illustrate how facial-expression measures from clinical interviews and speech-derived features from naturalistic recordings can provide complementary information about behavior across environments. Tracking these measures over time may complement clinical ratings by revealing how changes in depressive symptoms are expressed in multiple behavioral measures.

### Role of beta and aperiodic offset as potential biomarkers

In addition to behavioral changes, we identified longitudinal increases in right VC low-beta power and aperiodic offset accompanying clinical improvement across both clinic and NBU recordings. These observations are consistent with previous studies identifying beta activity and aperiodic offset as candidate neural biomarkers of depression severity (Alagapan et al., 2023; Hacker et al., 2025; Sonkusare et al., 2022). While brief clinical recordings revealed differences in these features between non-responder and responder visits, the NBU extended these findings by enabling their characterization during prolonged naturalistic behavior, including movement and social interactions. The observed shifts in spectral feature distributions across NBU visits suggest that these neural signatures can be detected beyond controlled resting-state recordings, despite variation in behavioral context. To assess whether stimulation parameters or sensing configurations could explain these findings, we examined changes in both spectral features following DBS programming adjustments and across recording configurations. Neither feature showed a significant increase immediately following programming adjustments, and the longitudinal increases were observed across recording configurations (Supplementary Figures 9 and 10). Together, these observations suggest that the longitudinal changes in low-beta power and aperiodic offset are not simply attributable to changes in stimulation settings or sensing configurations, supporting their potential relationship with clinical improvement.

### Sleep physiology as a potential marker of treatment response

Sleep disturbances are a prominent feature of bipolar disorder and mental health disorders more generally, yet the longitudinal effects of psychiatric DBS on sleep-related neural physiology remain poorly understood. Here, we observed a progressive increase in sleep spindle center frequency accompanying clinical improvement, evident in both intracranial LFP and frontal scalp EEG recordings. This finding is particularly interesting given that spindle frequency exhibits relatively stable, individual-specific characteristics across nights and throughout much of adulthood (Cox et al., 2017; Purcell et al., 2017). Although age-related differences in spindle frequency have been reported (Raud et al., 2025), changes over relatively short periods within adults are less well characterized. Previous studies have also identified altered spindle physiology in bipolar disorder, including reduced fast-spindle frequency compared with healthy controls (Ritter et al., 2018). While this finding provides relevant context, direct comparison is limited by differences in spindle populations and study design. Previous intracranial recording studies have similarly identified changes in sleep spindle physiology during neuromodulation. In patients receiving subcallosal cingulate DBS for treatment-resistant depression, spindle density increased following effective treatment (Van Rheede et al., 2024), whereas increased spindle frequency was reported during central thalamic DBS in a participant with severe traumatic brain injury (Adams et al., 2016; Gottshall et al., 2019). Together, these findings suggest that different aspects of spindle physiology may be sensitive to neuromodulation.

Sleep spindles arise from thalamocortical interactions and have been implicated in sleep-dependent memory consolidation and synaptic plasticity (Fernandez and Lüthi, 2020; Klinzing et al., 2019). In particular, the coordination of spindle activity with cortical slow oscillations is thought to facilitate the consolidation of recently acquired information (Klinzing et al., 2019). Emerging evidence also links slow oscillation-spindle coupling to emotional memory consolidation (Rodheim et al., 2023), raising the possibility that DBS-related changes in sleep physiology could support emotional learning and the consolidation of adaptive behavioral experiences, potentially enhancing the effects of psychotherapy and other behavioral interventions. However, the functional significance of spindle center frequency specifically remains unclear, as much of the evidence linking spindles to learning concerns their timing, density, and coupling rather than frequency. Whether the observed changes reflect altered thalamocortical dynamics or other physiological factors remains to be determined. Future studies combining repeated intracranial and scalp sleep recordings with measures of learning, memory, and behavioral treatment outcomes could determine whether changes in spindle physiology serve as biomarkers of therapeutic response or contribute directly to treatment-related plasticity.

### Biomarker investigation and symptom tracking through neuro-behavioral recordings

An important consideration for developing neural biomarkers of psychiatric symptoms is that relationships between neural activity and behavior may not remain stable as clinical states change. For example, the neural representation of a rewarding experience may differ substantially between periods of severe depression and clinical remission, even when the observable behavior is similar. This inconsistency presents a challenge for developing adaptive DBS systems that rely on neural features identified in a particular clinical state to guide stimulation over time. In Parkinson’s disease, adaptive DBS has largely focused on neural signatures associated with fluctuations in motor symptoms, whereas psychiatric DBS typically produces more gradual changes in mood, behavior, and the neural circuits underlying these processes. Consequently, neural biomarkers identified before treatment may not retain the same relationship to symptoms as patients improve. The NBU also provides an opportunity to evaluate the sensitivity and specificity of candidate neural biomarkers by examining their relationship to targeted symptoms or behaviors across ethologically relevant behavioral contexts. Repeated, synchronized neural and behavioral recordings in the NBU provide an opportunity to characterize how these relationships evolve during treatment, an important step toward developing closed-loop neuromodulation strategies that remain effective across changing clinical states.

More broadly, our findings demonstrate that changes in psychiatric symptoms can be accompanied by several neural and behavioral signatures. Repeated neural and behavioral measurements may help distinguish how different symptom dimensions change over time. Our study demonstrates a longitudinal neuro-behavioral monitoring framework that integrates neural and behavioral features to help interpret candidate biomarkers and clarify how they relate to changes in psychiatric symptom severity. The Neuro-Behavioral Monitoring Unit provides a complementary recording environment that bridges chronic at-home monitoring and short-duration clinical assessments, enabling repeated high-resolution investigation of intracranial neural activity within naturalistic behavioral contexts. By integrating these recordings with longitudinal clinical and wearable measures, our framework supports the investigation of neural and behavioral changes accompanying psychiatric symptom improvement across timescales. The presented findings provide a foundation for future studies to determine whether multimodal measurements can yield reproducible biomarkers for monitoring psychiatric symptoms and informing personalized neuromodulation therapies.

## Methods

### Study design

We conducted this study as part of an ongoing, prospective, single-center clinical trial investigating the safety, feasibility, and preliminary efficacy of DBS for TRBD (ClinicalTrials.gov identifier: NCT06599099). Here, we report data from the first participant enrolled in the trial, who underwent bilateral implantation of a sensing-enabled DBS device (Medtronic Percept RC) targeting the ventral capsule (VC). The participant provided written informed consent before enrollment, and the study was approved by the Baylor College of Medicine Institutional Review Board (H-53761) and conducted under a U.S. Food and Drug Administration Investigational Device Exemption (IDE G240035). Supplementary Table 1 provides the participant’s demographic characteristics. The clinical trial includes an initial open-label stimulation period followed by a blinded stimulation-discontinuation phase. In this study we analyzed exclusively data collected before the discontinuation phase and did not investigate the effects of stimulation withdrawal. Over 387 days, we collected neural and behavioral data at home, in the outpatient clinic, and in the Neuro-Behavioral Monitoring Unit (NBU). We conducted seven NBU visits in total. The baseline visit (Month −2) occurred before DBS implantation, and neural data were unavailable for the Week 2 visit due to streaming errors, leaving five NBU visits with neural recordings.

### DBS surgery

We bilaterally implanted DBS leads (Medtronic SenSight) targeting the VC. We guided surgical targeting using preoperative magnetic resonance imaging (MRI) and selected the final electrode trajectories based on awake intraoperative behavioral testing, as previously described (Shofty et al., 2023). We connected the implanted leads via extension cables to the Medtronic Percept RC DBS implant, enabling chronic neural sensing and therapeutic stimulation.

### Imaging protocol and DBS electrode localization

We acquired preoperative high-resolution T1-weighted magnetic resonance imaging (MRI) using a 3 Tesla Siemens MAGNETOM Prisma Fit scanner and performed postoperative noncontrast helical computed tomography (CT) on the day of electrode implantation. We localized DBS electrodes using Lead-DBS v3.0 (Neudorfer et al., 2023). We linearly coregistered preoperative MRI and postoperative CT images using Advanced Normalization Tools (ANTs) (Avants et al., 2009), followed by nonlinear normalization to MNI 2009b standard space using the ANTs Symmetric Normalization (SyN) algorithm. We corrected for postoperative brain deformation using the coarse mask approach for brain shift correction (Schönecker et al., 2009). We automatically reconstructed electrode trajectories using the Precise and Convenient Electrode Reconstruction for Deep Brain Stimulation (PaCER) toolbox, followed by visual inspection and manual adjustments (Husch et al., 2018). We subsequently visualized electrode locations using Lead Group and the 7 Tesla ex vivo 100 μm brain atlas (Edlow et al., 2019). Supplementary Figure 1 illustrates the locations of individual DBS electrode contacts.

### Medication history

Before DBS activation, the levothyroxine and lithium doses were adjusted, and iloperidone was initiated 34 days before activation. After activation, lithium was reduced from 900 mg to 750 mg on day 169 and to 600 mg on day 266, while iloperidone was discontinued on day 46 and briefly restarted and stopped on day 231. For akathisia, propranolol was started on day 36 and stopped on day 114, when gabapentin was initiated; the recorded clonazepam dose for anxiety decreased from 1.5 mg on day 50 to 0.5 mg on day 239. All medication changes are displayed in Supplementary Table 2.

### Longitudinal wearable, neural and clinical analysis

We aligned daily smart ring (Oura) measurements and chronic local field potential (LFP) recordings with clinician-rated Montgomery–Åsberg Depression Rating Scale (MADRS) and Young Mania Rating Scale (YMRS) scores, and Patient Health Questionnaire (PHQ-8) depression and Altman Self-Rating Mania Scale (ASRM) self-reports collected through Qualtrics. We defined clinical response as a ≥50% reduction in MADRS score from the preoperative baseline (Leucht et al., 2017). We further defined DBS stimulation turned on as “Day 0”, and aligned all recordings to local time. During clinical visits we downloaded neural recordings periodically to a clinician tablet and obtained wearable smart ring recordings through the Oura API.

### Wearable analysis

We extracted from the smart ring recordings sleep duration, sleep efficiency, sedentary time, step count, and three circadian activity metrics: relative amplitude (RA), interdaily stability (IS), and intradaily variability (IV). We calculated RA from minute-level metabolic equivalents (METs) as:

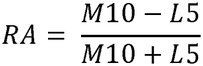

where *M*10 and *L*5 represent the highest mean activity over 10 consecutive hours and the lowest mean activity over 5 consecutive hours within a calendar day, respectively. Higher RA values indicate a greater contrast between the most and least active periods of the day. We further quantified the consistency of daily activity rhythms across days using 15-minute activity bins within trailing seven-day windows:

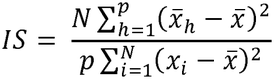

where *x_i_* represents the activity value in the i-th 15-minute bin, *x̅* is the mean activity across the observation window, *x̅_h_* the mean activity at the corresponding time-of-day bin across valid days, *N* is the total number of valid activity bins, and *p*=96 is the number of 15-minute bins per day. Higher IS values indicate greater regularity of daily activity patterns across days. We further quantified IV by the fragmentation of activity rhythms within days using consecutive 15-minute activity bins within trailing seven-day windows:

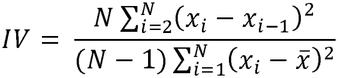

where *x_i_* represents the activity value in the i-th 15-minute bin, *x̅* the mean activity across the observation window, and *N* is the total number of valid activity bins. Higher IV values indicate greater fragmentation of activity rhythms, reflecting more frequent transitions between periods of activity and rest. To minimize artifacts, we excluded MET values below 0.9 and periods of constant MET values of 0.9 lasting at least six consecutive hours. We required at least 18 hours of activity data per day for circadian analyses and at least three valid days within each seven-day window for IS and IV calculations. Additional smart ring behavioral measures included awake time, deep and REM sleep duration, sleep latency, mean METs and MET-minutes by activity level, resting time, sleep heart rate, sleep heart rate variability, respiratory rate, and oxygen saturation.

### Chronic neural signal processing

We followed previously described methods for chronic LFP preprocessing and neural predictability analysis (Zhou et al., 2026). We corrected overvoltage artifacts using OvER (Overvoltage Event Removal) (Hanish et al., 2025), interpolated gaps of up to two hours using piecewise cubic Hermite interpolation, and standardized power within each day. For each hemisphere, we fitted separately a no-intercept first-order autoregressive AR(1) model using the preceding two days of data and evaluated its performance on the following day. We required at least 144 training and 72 test observations. We then defined daily ΔR² as prediction R² minus that hemisphere’s mean pre-DBS R².

### Wearable, neural, and clinical associations

We paired wearable measures with same-day ΔR² values. For MADRS and YMRS, we averaged wearable measures and ΔR² over nonoverlapping 14-day windows, with a two-day buffer to minimize travel-related effects around in-person assessments. For PHQ-8 and ASRM, we used the seven calendar days preceding each self-report, excluding the assessment day. We required at least three valid days and 50% data coverage for each window. We compared daily ΔR² between the pre-activation and clinical-response periods using two-sided permutation tests with 10,000 permutations of seven calendar day blocks. We adjusted all reported Spearman correlation p values using the Benjamini–Hochberg false discovery rate (FDR) separately within each hemisphere and across five groups of associations: clinical scores and ΔR², self-report scores and ΔR², behavioral measures and ΔR², clinical scores and behavioral measures, and self-report scores and behavioral measures.

### High-resolution neural streaming analysis

We recorded LFP data at a sampling rate of 250 Hz using the BrainSense streaming function of the Medtronic Percept DBS implant within NBU visits and in-clinic resting-state recordings. We used two recording modes: indefinite streaming with DBS stimulation OFF, which allowed simultaneous LFP recordings from all available contacts on both hemisphere electrodes; and separately BrainSense time-domain streaming when stimulation was ON, recording LFP activity from contact pairs surrounding the stimulating contacts. Individual recording contact configurations varied per NBU visit, and are visualized in Supplementary Figure 5. For each NBU visit, we extracted raw LFP data from Percept JSON files using *perceptparser*, a dedicated software package for processing Medtronic Percept recordings (“ProvenzaLab/perceptparser,” 2026). We further manually inspected data quality and annotated artifacts using a dedicated open-source software package for NBU LFP processing *nbu_lfp_preproc* (“ProvenzaLab/nbu_lfp_preproc,” 2026). We divided DBS-LFP recordings into hourly segments and visually inspected each window to identify periods containing artifacts. We excluded segments with substantial artifacts and applied a previously described ECG artifact removal method to segments affected by cardiac artifacts (Neumann et al., 2021). We then concatenated cleaned segments to generate a continuous time series for each NBU visit. Within each contiguous segment of each channel, we centered the signal on its median and scaled it by its median absolute deviation (MAD). We flagged peaks in the absolute normalized signal that reached at least 20 times the interquartile range of the normalized segment and manually inspected each flagged event. We further excluded the surrounding 10-second time window of each detected artifact.

### Resting-state and NBU neural recording analysis

We acquired two-minute resting-state recordings in either the clinic psychiatrist’s office or selected NBU segments where the patient was visibly at rest without social interaction, movement or speaking. For four visits we did not record neural resting-state recordings. For the remaining n=12 visits, we computed power spectral density using Welch’s method (*scipy.signal.welch*) (Virtanen et al., 2020). We then applied *specparam* (Donoghue et al., 2020) (fitting range 0-100 Hz, aperiodic mode “fixed”, default parameters v2.0.0) to estimate the aperiodic exponent and offset components, removed the aperiodic component and computed within canonical frequency bands the cumulative power: delta (1–4 Hz), theta (4–8 Hz), alpha (8–15 Hz), low beta (15–20 Hz), high beta (20–30 Hz) and low gamma (30–50 Hz). We excluded the high gamma frequency range due to stimulation artifact and on-device hardware low-pass filter contaminations. We then statistically compared neural features across non-responder and responder visits, defined by ε50% MADRS reduction to pre-DBS baseline. We computed two-sided permutation tests (n=10000 permutations) and corrected the resulting p-values using the Benjamini–Hochberg multiple-comparison method (Figure 3c-d). For neural comparison within daytime NBU recordings (Figure 4f-g), we applied the above-described neural signal processing for each 10-second window. We computed median 5-minute values and compared using two-sided permutation tests (n=10000 permutations) each visit against the “Day −1” stimulation OFF baseline visit, and corrected the resulting p-values for multiple comparisons using the Benjamini-Hochberg method. We further assessed whether changes in stimulation settings could account for changes in computed neural features observed across NBU visits. We first activated DBS in the NBU at the transition from “Day −1” to “Day 0” and subsequently also adjusted stimulation parameters during programming in the NBU (Supplementary Figure 6). Within each visit, we used two-sided permutation tests (n=10000 permutations) to compare both neural features before and after changes in stimulation settings (Supplementary Figure 9). We also compared right ventral capsule aperiodic offset and low beta power across NBU visits to assess whether recording configurations could affect these measures. We compared aperiodic offset and low-beta power across recordings obtained using contact pairs 0–2, 0–3, and 1–3, using two-sided permutation tests with Benjamini–Hochberg correction.

### Behavioral Facial Expression Analysis

Within each clinical interview we recorded patient facial expressions using a dedicated camera, either GoPro Hero 6 in the psychiatrist’s office or Blackfly S GiGE 23S3C FLIR in the NBU environment, using frame rates of 30 or 29 Hz, respectively. For n=16 visits including behavioral video recordings we converted video frames to grayscale using the OpenCV computer vision library (Bradski, 2000). We then detected faces using the OpenCV *detectMultiScale* algorithm with the pretrained Haar cascade classifier (*haarcascade_frontalface_default*; scale_factor=1.1; min_neighbors=5). We extracted Facial Action Units (FAUs) using OpenGraphAU (Luo et al., 2022) from the detected faces with a pretrained ResNet-18 model. Specifically, we computed FAUs 1, 2, 4, 5, 6, 7, 9, 10, 11, 12, 13, 14, 15, 16, 17, 18, 19, 20, 22, 23, 24, 25, 26, 27, 32, 38, 39, L1, R1, L2, R2, L4, R4, L6, R6, L10, R10, L12, R12, L14, and R14. We then applied Principal Component Analysis (n=2 components) across all concatenated frame-wise FAUs and applied the k-means clustering algorithm (n=3 clusters), using the *scikit-learn* library (default parameters v1.9.0) (Pedregosa et al., 2011). We then computed the Pearson correlation (*scipy.stats.pearsonr*) (Virtanen et al., 2020) between MADRS scores and the relative time spent in each computed cluster during each clinical interview.

### Patient speech analysis

Within the NBU we continuously recorded audio in both sleep and lounge rooms using Audio-Technica PRO44 microphones with a sampling rate of 32 kHz. We downsampled each recording to 16 kHz and used the speaker diarization pipeline from pyannote (Bredin, 2023) to identify speech turns, allowing one to three speakers and setting a minimum on-duration of 1 s and a maximum off-duration of 0.75 s. For each turn, we recorded its start and end times and speaker label, extracted the corresponding audio samples and saved them as separate WAV files. We then computed speech embeddings using the *pyannote wespeaker-voxceleb-resnet34-LM* model and manually annotated five patient-speech utterances. We computed cosine distances between the embeddings of all detected utterances and the annotated reference embeddings, averaged cosine distances across the five comparisons, and visualized the embedding cosine distance distribution across NBU visits (Figure 4h). After manual review we classified segments with a mean distance below a threshold of 0.7 as patient speech. We then used the pretrained speech foundation model *wav2vec2-large-robust-12-ft-emotion-msp-dim* (Wagner et al., 2023), which was fine-tuned on the MSP-Podcast corpus for speech emotion recognition. For each analyzed speech segment, we extracted model-derived predictions of valence, arousal, and dominance and statistically compared their distributions using two-sided permutation tests (n=10000 permutations) across NBU visits (Figure 4i) and corrected the resulting p-values for multiple comparisons using the Bonferroni method.

### Sleep EEG pre-processing

We recorded EEG activity during sleep using the CGX EEG patch at a sampling rate of 500 Hz, with data stored locally on the EEG patch. The device recorded EEG signals from two frontal channels, approximately corresponding to Fp1 and Fp2 based on the standard 10–10 EEG montage, in addition to electrode impedance, accelerometry, and network timestamps. We excluded periods with electrode impedance exceeding 10 kΩ, bandpass-filtered the remaining EEG recordings between 0.1 and 100 Hz, and downsampled signals to 64 Hz. We then used *ezscore*, a sleep staging model fine-tuned for forehead EEG recordings (Coon et al., 2025), to classify sleep stages into Wake, REM, N1, N2, N3, or Artifact within consecutive 30-second epochs. To synchronize EEG with simultaneous DBS-LFP recordings, we separately downsampled the raw EEG data to 250 Hz, matching the DBS-LFP sampling rate. We aligned EEG and LFP recordings using network timestamps and subsequently mapped the *ezscore*-predicted sleep stages onto the synchronized neural recordings. We split each channel of continuous neural data (DBS-LFP and EEG) into their 30-second sleep-stage epochs and rejected epochs with normalized power that exceeded a median + 4 × MAD threshold within each channel and sleep stage during the same night. We specified sleep onset as the first non-Wake labeled epoch and sleep offset as the last non-Wake labeled epoch (REM/N1/N2/N3). We labeled data outside the sleep onset and offset bounds as daytime wake, and separately labeled wake epochs interspersed throughout sleep as nighttime wake.

### Spindle event detection

We automatically detected sleep spindle events in each neural recording using a previously described algorithm (Wamsley et al., 2012), which was evaluated in a comparative study (Warby et al., 2014). Briefly, we bandpass-filtered the signals within the sigma frequency band (10–16 Hz), applied the Hilbert transform to extract the amplitude envelope, and identified spindle events based on a duration threshold (0.5 – 2.0 seconds) and an amplitude threshold factor (2 standard deviations). For each detected spindle, we calculated its duration, maximum amplitude, mean amplitude, and center frequency. We estimated the center frequency as the frequency with the highest power within the sigma band (10–16 Hz), using Welch’s power spectral density (PSD) method.

### Spindle feature comparisons

We compared spindle features across NBU visits throughout the patient’s DBS treatment course including spindle density (number of spindle events per N2 or N3 minute of sleep) and spindle center frequency (frequency value with the greatest power within a spindle event). To generate feature distributions, we divided the recordings into continuous 5-minute blocks containing at least 3 minutes of sleep classified as N2 or N3 and calculated the median spindle features within each block. We summarized spindle features using the median within each 5-minute block rather than treating individual spindle events as independent observations. This approach reduced the influence of outliers and provided a consistent temporal resolution for within-participant statistical comparisons across visits. We excluded blocks containing fewer than two spindle events. We compared each follow-up visit with the Day −1 baseline using two-sided permutation tests (10,000 permutations) and adjusted p values using the Benjamini–Hochberg procedure. For each baseline–follow-up comparison, we permuted visit labels across 5-minute blocks, assuming that block-level spindle features were exchangeable between the two visits under the null hypothesis. To account for differences in recording configurations, we restricted statistical comparisons to recordings acquired from the same pair of sensing contacts. We used linear mixed-effects models to explore potential confounding factors predicting sleep spindle frequencies separately for EEG and DBS VC recordings. Predictors included time since DBS activation in months, total sleep duration in hours, percentages of sleep spent in N2, N3, and REM, sleep efficiency, DBS amplitude (mA), and MADRS scores. We furthermore included NBU visit as a random effect and report standardized regression coefficients, expressed as estimated change in spindle center frequency in standard deviations (Supplementary Figure 14). We adjusted the regression p values for the false discovery rate (FDR), accounting for the total number of tests using the Benjamini-Hochberg method.

### Code and Data availability

The data that support the findings of this study are available from the corresponding author upon reasonable request. All code is publicly available on GitHub: https://github.com/ProvenzaLab/TRBD_case_report

## Data Availability

All data produced in the present study are available upon reasonable request to the authors

## Supplementary Tables

**Supplementary Table 1.**
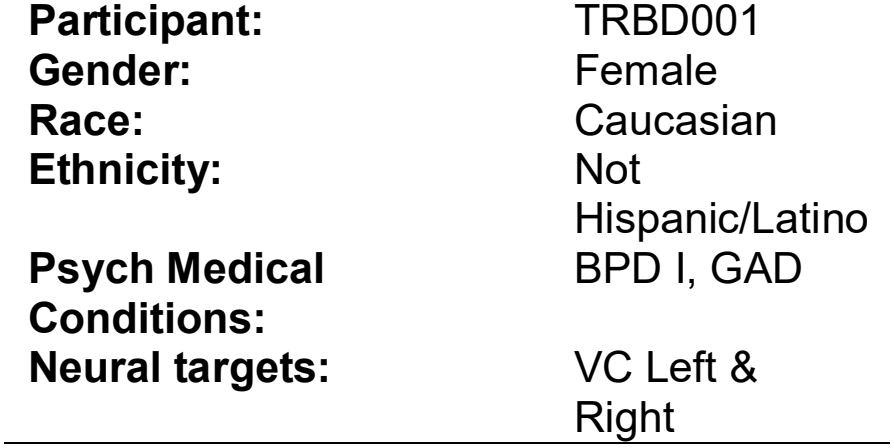
Patient demographics. BPD I= Bipolar Disorder Type I, GAD=Generalized Anxiety Disorder, VC=Ventral Capsule

### Displayed in attached supplementary_tables.xlsx

Supplementary Table 2 – **Medication changes relative to DBS activation.** Negative days indicate events before activation. Each entry lists the event (start, stop, or change), medication, indication, and recorded dose in milligrams. Abbreviations: BPD = bipolar disorder; DBS = deep brain stimulation; mg = milligrams.

### Displayed in attached supplementary_tables.xlsx

Supplementary Table 3 – **Chronic neural, behavioral, and clinical associations including all wearable-derived measures.** Correlation measures are displayed using Spearman’s rho, in addition to number of samples, permutation-test p-values and Benjamini-Hochberg FDR-adjusted permutation p-values. MADRS=Montgomery–Åsberg Depression Rating Scale, YMRS=Young Mania Rating Scale, PHQ-8=8-item Patient Health Questionnaire, ASRM=Altman Self-Rating Mania Scale.

### Displayed in attached supplementary_tables.xlsx

Supplementary Table 4 – **Neural feature changes in left and right VC recordings during non-responder and responder recordings.** Statistical comparisons are displayed between non-responder and responder groups.

### Displayed in attached supplementary_tables.xlsx

Supplementary Table 5 – **Neural feature changes in the Neuro-Behavioral Monitoring Unit separated per visit.** Each neural feature is statistically compared against the “Day −1” baseline visit.

### Displayed in attached supplementary_tables.xlsx

Supplementary Table 6 – **Valence/Arousal/Dominance audio features for patient speech in the Neuro-Behavioral Monitoring Unit separated per visit.** Each measure is statistically compared against the “Day −1” baseline visit.

### Displayed in attached supplementary_tables.xlsx

Supplementary Table 7 – **Overall sleep and individual sleep stage durations.** Recorded durations for total Oura bedtime, total clean CGX sleep time, NREM 1-3, and REM sleep in format HH:MM:SS.

### Displayed in attached supplementary_tables.xlsx

Supplementary Table 8 – **EEG and DBS-LFP sleep spindle center frequency statistics.** Permutation test p-values FDR corrected, Hedges’ g comparisons are shown for 5-minute median sleep spindle center frequencies between Day −1 baseline visit and all other visits.

### Displayed in attached supplementary_tables.xlsx

Supplementary Table 9 - **EEG and DBS-LFP sleep spindle density statistics**. Permutation test FDR corrected p-values, comparing 5-minute median sleep spindle densities to the Day −1 baseline visit, are displayed in parentheses.

## Supplementary Figures

**Supplementary Figure 1.**
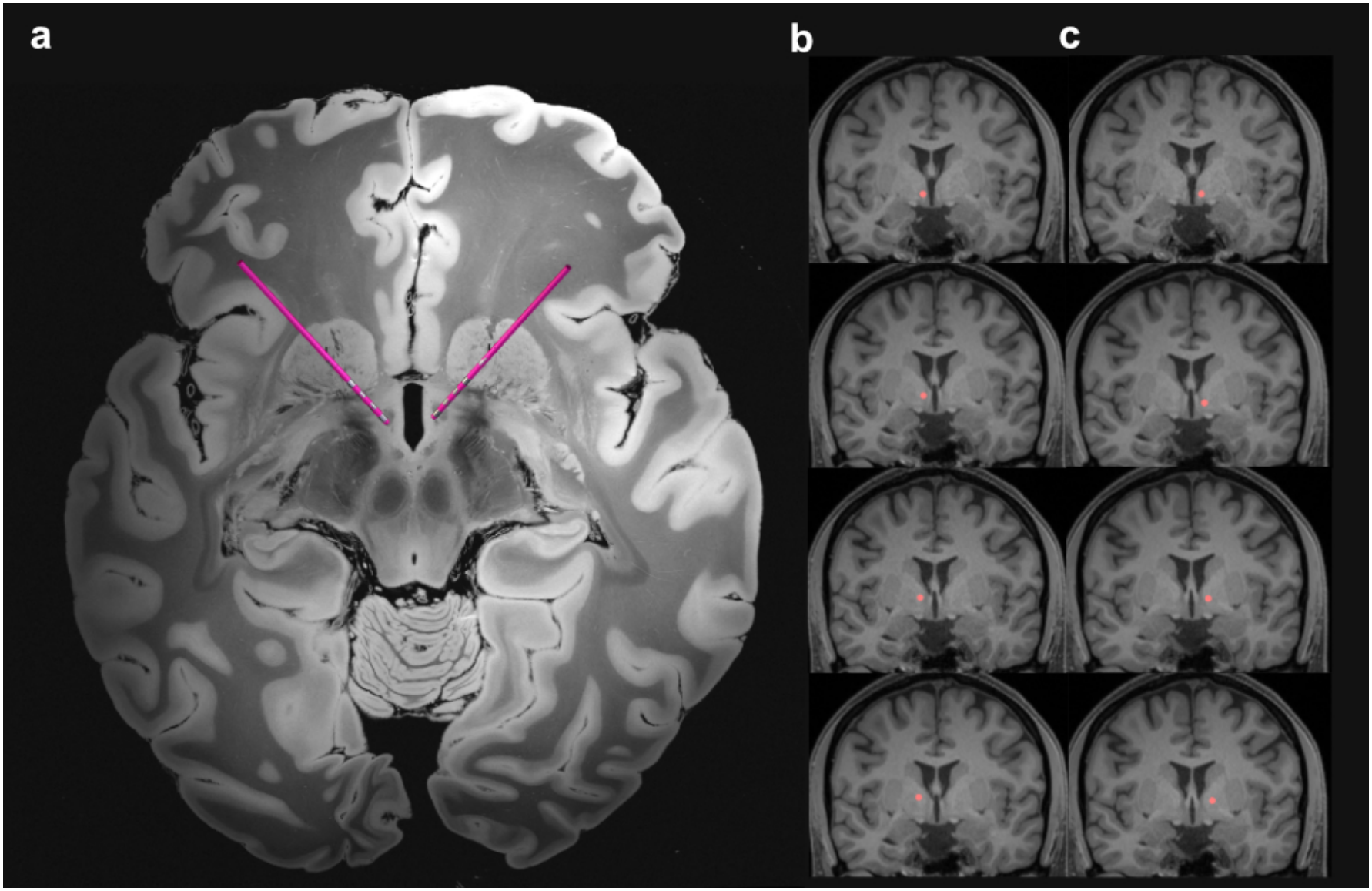
DBS electrode localizations in the VC target. Localizations are shown in (a) MNI standard space. (b) Left and (c) right contact-individual native space contact visualizations (from top to bottom: contacts 0, 1a, 2a, 3).

**Supplementary Figure 2.**
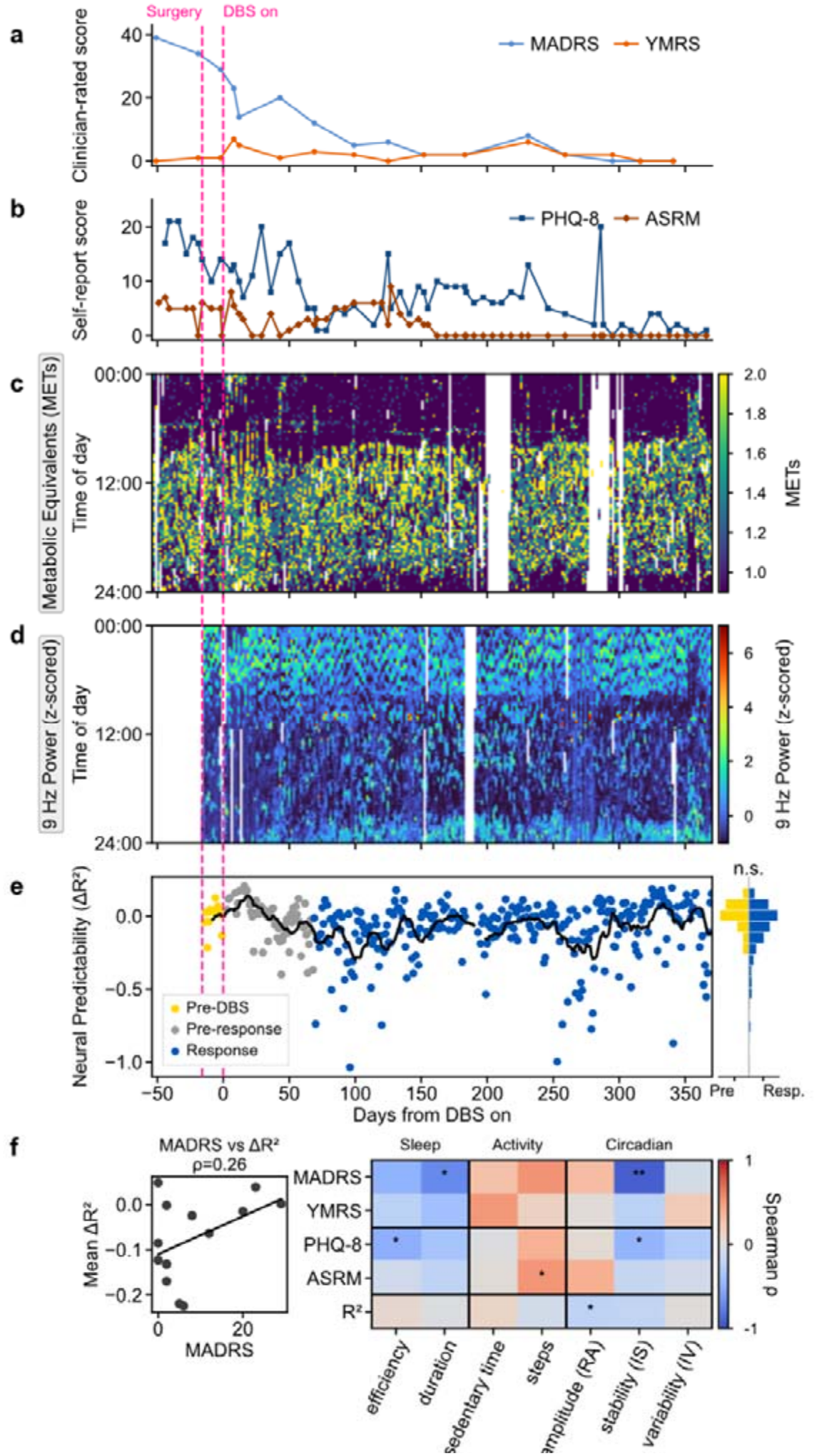
Left Hemisphere Chronic Neuro-Behavioral Trajectories. (a) Montgomery–Åsberg Depression Rating Scale (MADRS) and Young Mania Rating Scale (YMRS) symptom fluctuations relative to DBS surgery and DBS stimulation. (b) Patient Health Questionnaire – 8 (PHQ-8) and Altman Self-Rating Mania Scale (ASRM) symptom fluctuations relative to DBS surgery and DBS stimulation. (c) Continuous wearable-derived physical activity (metabolic equivalents; METs) across the study period. (d) Chronic home recordings of left-hemisphere narrow-band 9-Hz neural power demonstrating progressive alterations following DBS therapy. (e) Changes in longitudinal neural predictability, derived as moving window autoregressive R^2^ prediction performance, show a non-significant decrease with 50% MADRS depression severity responder reduction in the left VC. (f) Left: Non-significant positive correlation of MADRS and R^2^ autoregressive neural predictability. Right: Behavioral sleep, activity and circadian wearable feature correlations with clinical depression and mania scores (MADRS, YMRS) and R^2^ autoregressive neural predictability. RA – Relative Amplitude, IS – Interdaily Stability, IV - Intradaily Variability.

**Supplementary Figure 3.**
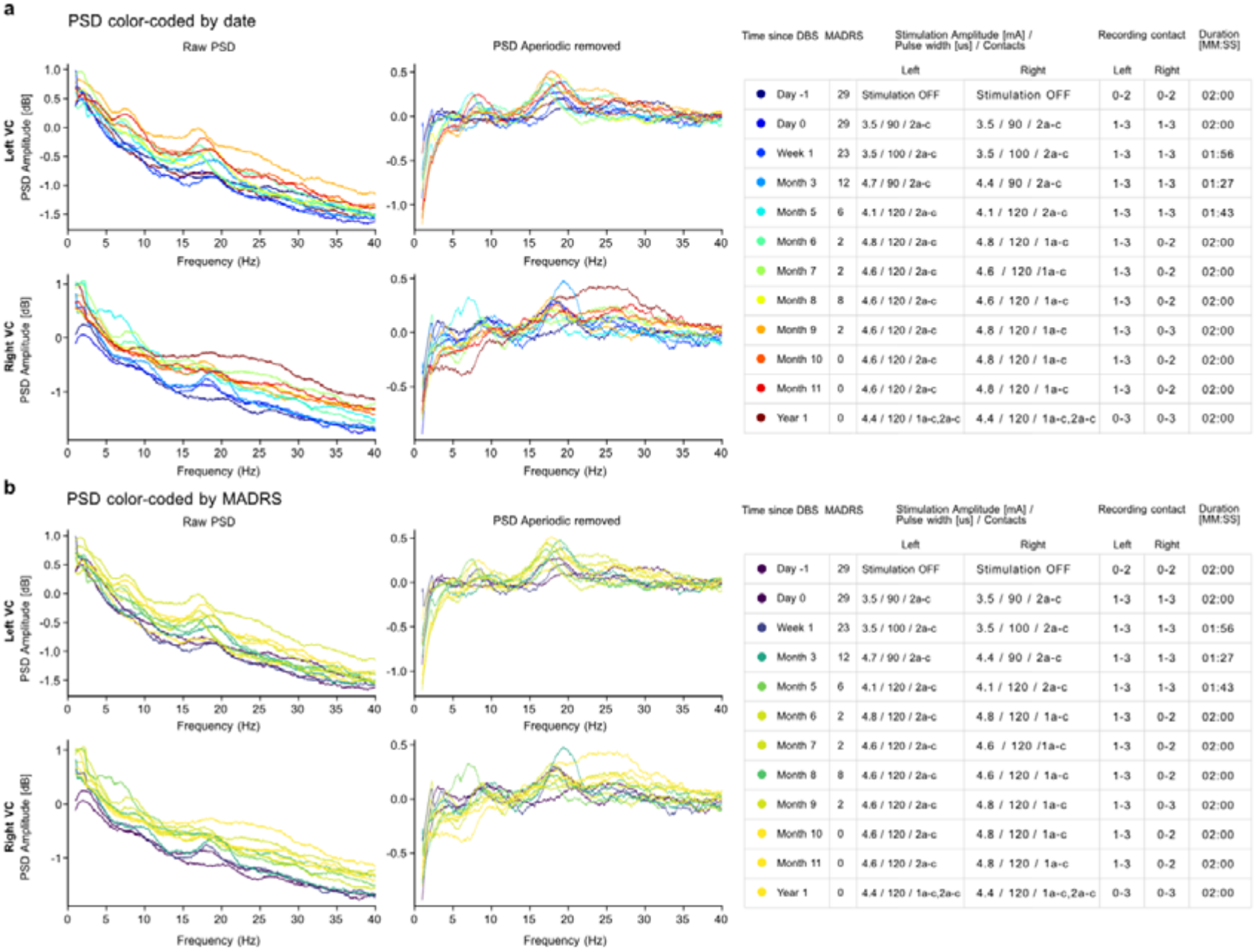
Resting-state power spectra color-coded by clinical visit. Left (top) and right (bottom) VC raw and aperiodic-component-removed power spectra, color-coded by (a) visits and (b) MADRS. Individual days, MADRS scores, left and right stimulation parameters including stimulation amplitude (mA), pulse width (us) and stimulation contacts are displayed.

**Supplementary Figure 4.**
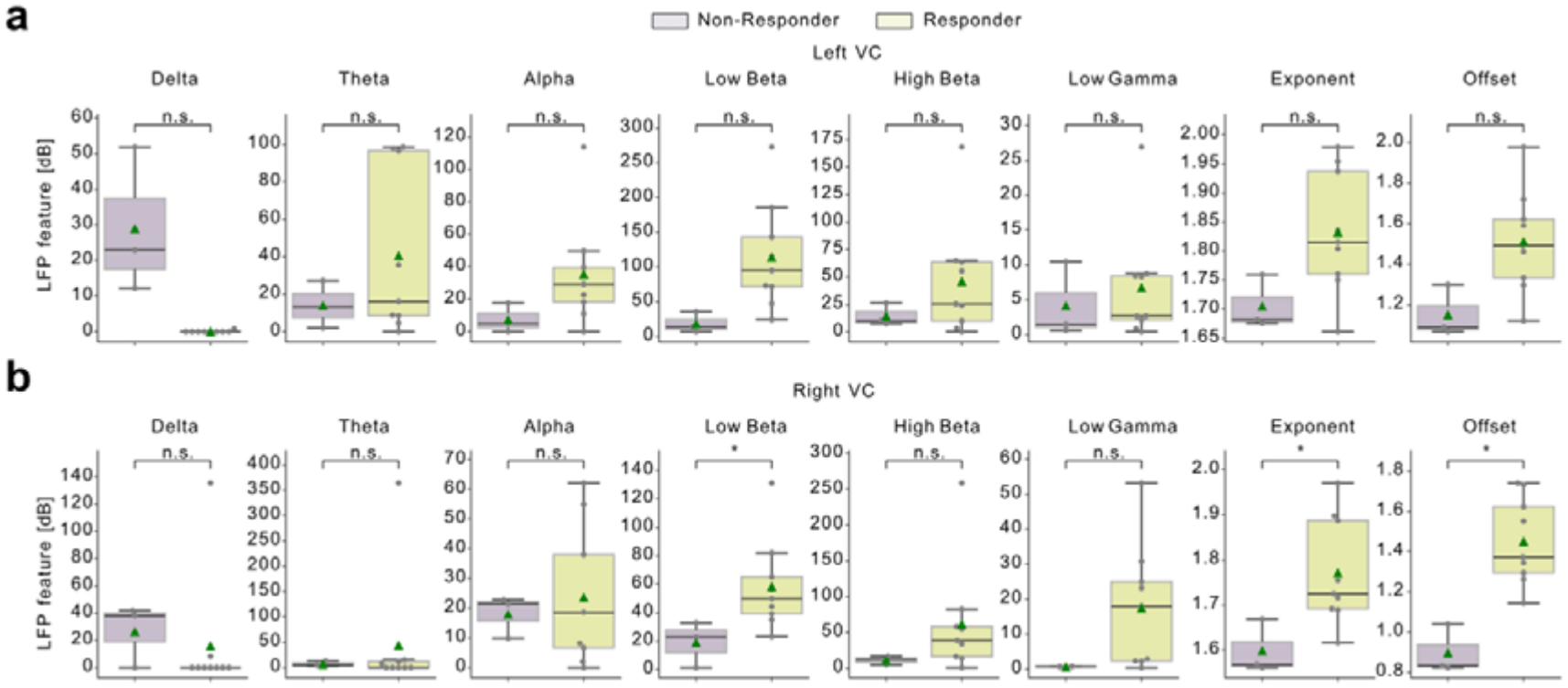
Resting-state neural feature distributions. Individual visit distributions across non-responder (n=3) and responder (n=9) visits displayed for band-power, after aperiodic component subtracted power spectra, and aperiodic components for (a) left and (b) right VC recordings. Boxplots summarize the following distributions: The center line of the box indicates the median, the green triangle the mean, and the bottom and top edges of the box indicate the 25th and 75th percentiles, respectively. The top black line shows statistical comparisons between non-responder and responder groups using two-sided permutation tests after Benjamini-Hochberg multiple-comparison correction (n.s. for not significant, \**p*<0.05, \*\**p*<0.01, \*\*\**p*<0.001).

**Supplementary Figure 5.**
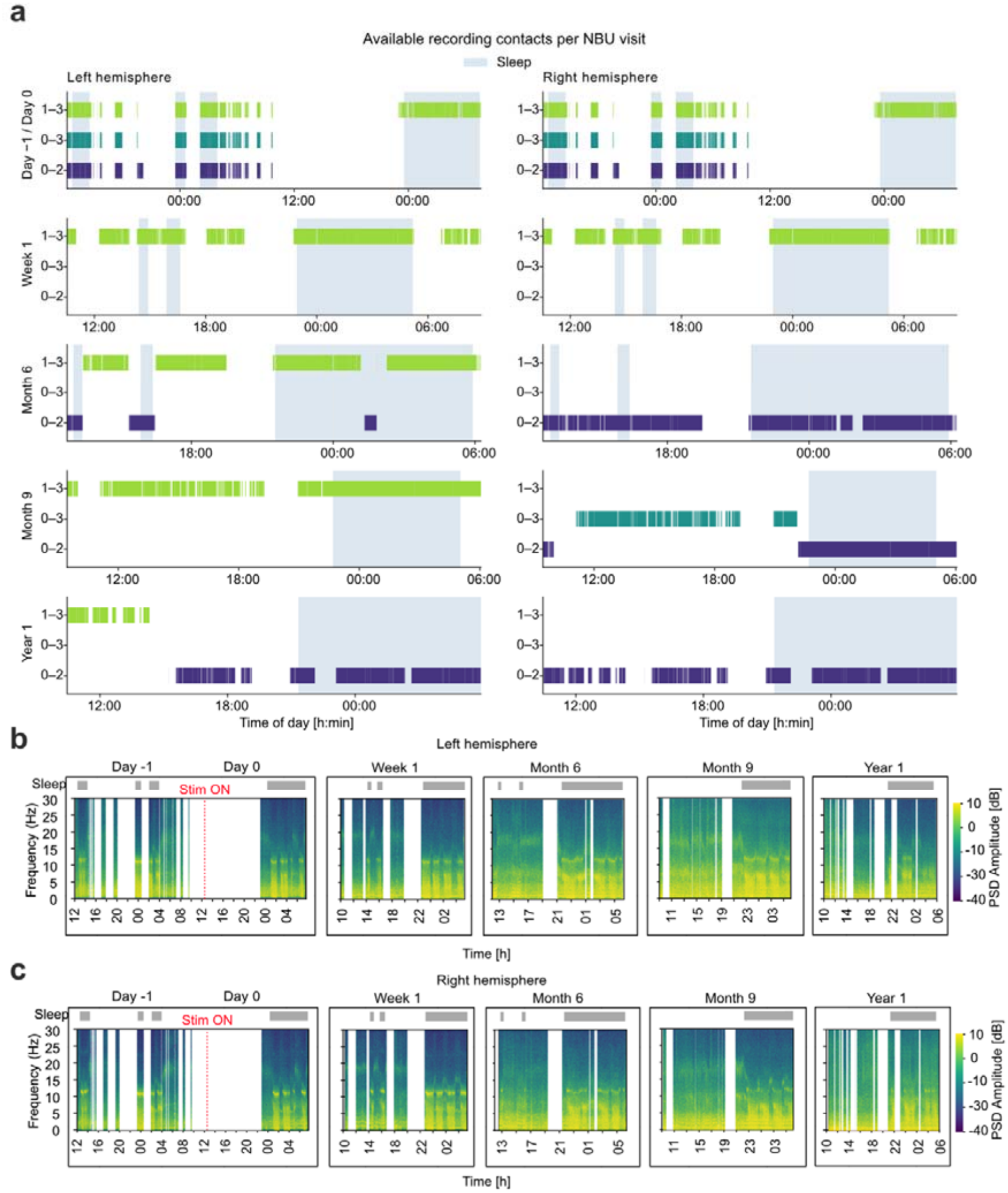
VC DBS-LFP time-frequency changes across NBU visits. (a) Recording configuration across NBU visits. Gray shaded areas mark sleep. (b) Left and (c) right VC power spectra computed using 10 s windows for individual NBU visits. Gray bars above the time-frequency plots indicate sleep. The red line marks the onset of stimulation during the first NBU visit (Day −1 and Day 0).

**Supplementary Figure 6.**
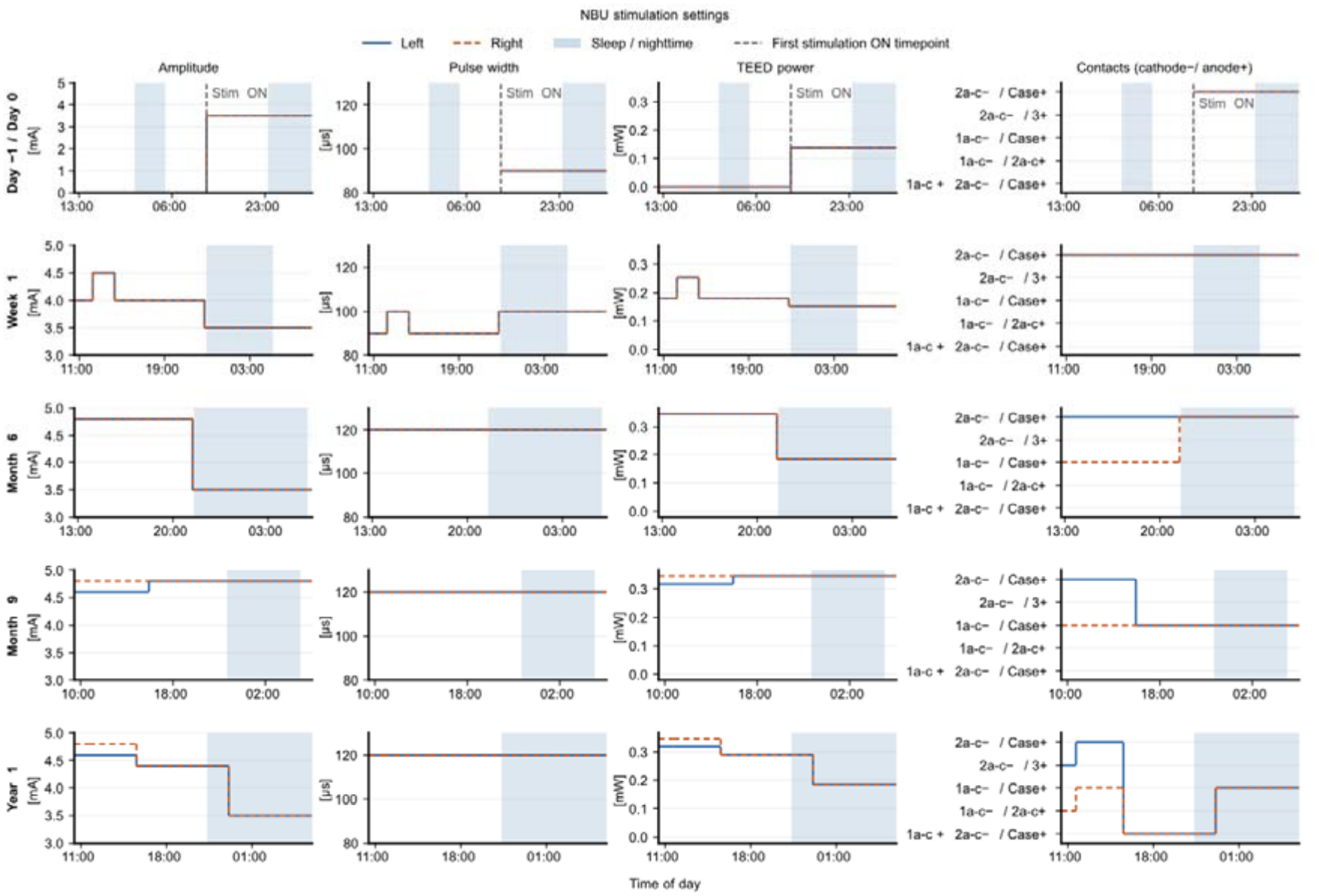
Stimulation parameter changes in the Neuro-Behavioral Monitoring Unit. Rows display different NBU visits. The dashed line in the Day −1/Day 0 visit marks the time point when stimulation was first turned ON. Left and right VC settings are color-coded for amplitude, pulse width, total electrical energy delivered (TEED) and selected stimulation contact configuration. TEED calculation assumes an impedance of 1 kΩ.

**Supplementary Figure 7.**
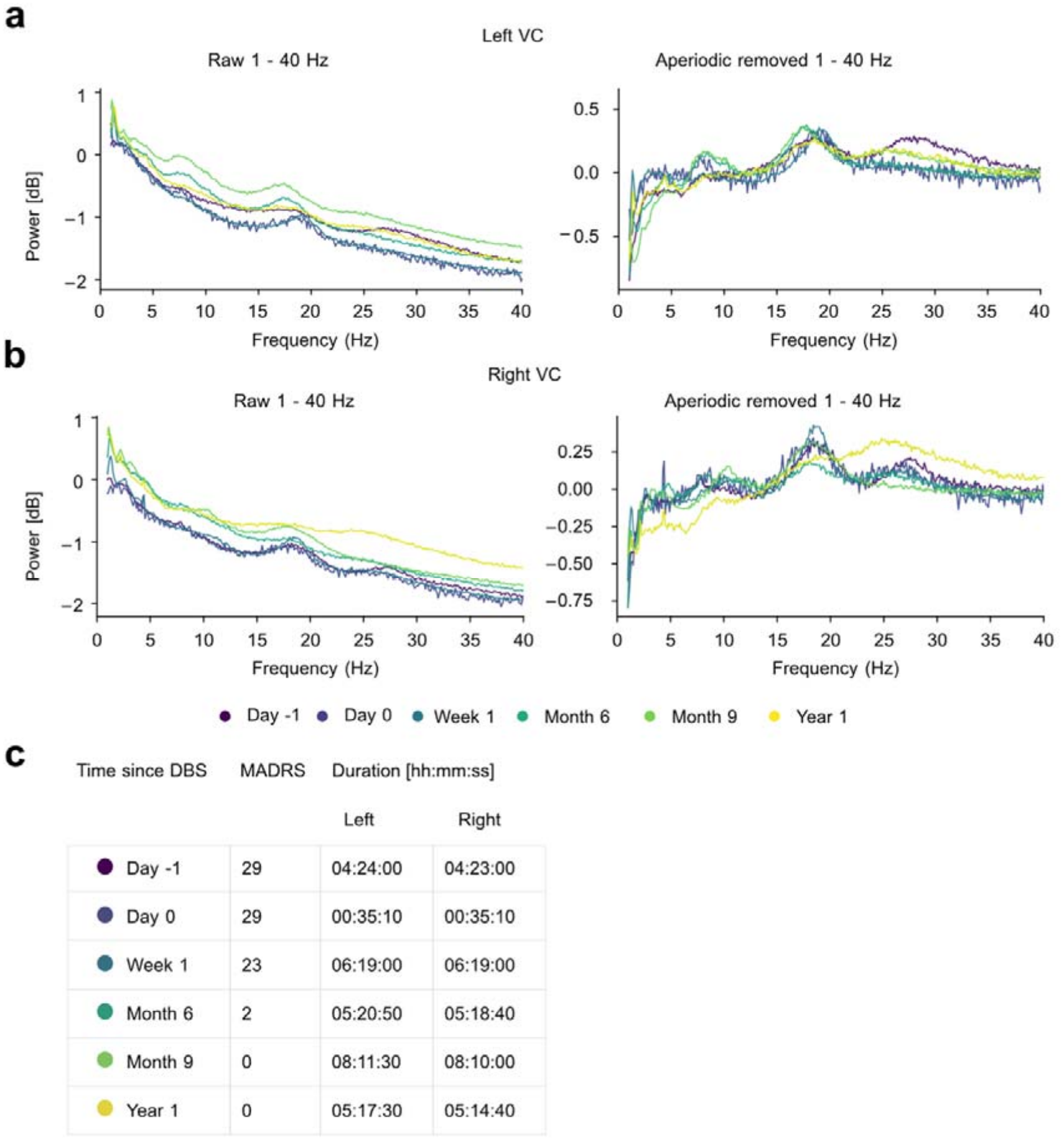
Mean VC DBS-LFP power spectra per NBU visit. Individual NBU visits are displayed color-coded, separated by raw and aperiodic-component-removed power spectra within 0 - 40 Hz and 0 - 100 Hz frequency ranges for (a) left and (b) right VC recordings. (c) Daytime left and right recording durations and respective MADRS scores.

**Supplementary Figure 8.**
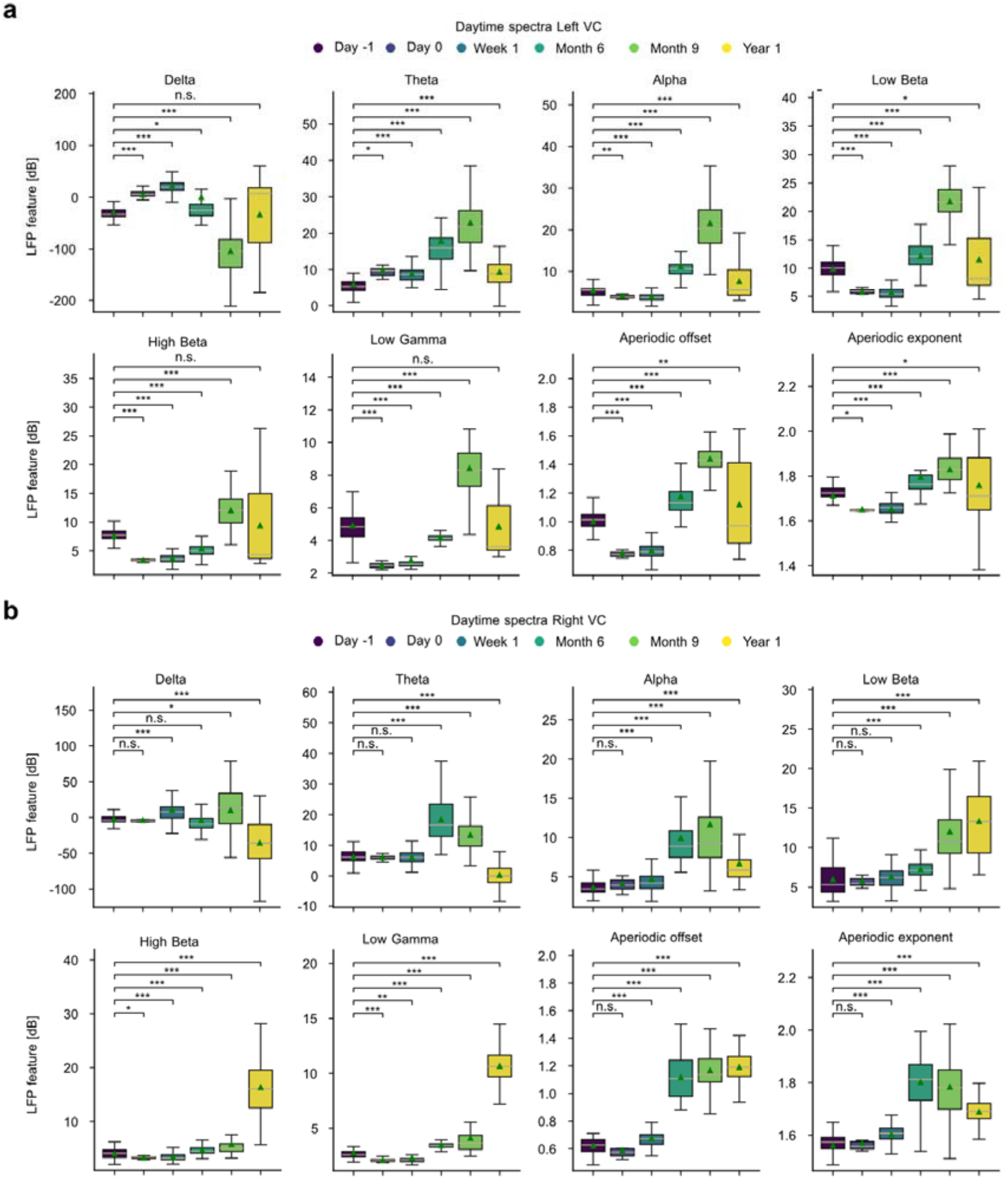
Frequency-band and aperiodic component feature boxplots across NBU visits. Distributions of 5-minute median daytime band power and aperiodic features from (a) left and (b) right DBS-LFP recordings. Statistical significance is displayed based on comparisons of each NBU visit with baseline Day −1 visit (Stimulation OFF), false discovery rate corrected. All boxplots summarize the following distributions: The center line of the box indicates the median, the green triangle the mean, and the bottom and top edges of the box indicate the 25th and 75th percentiles, respectively. The top black line shows statistically significant differences compared to the baseline visit (Day −1) using two-sided permutation testing (n.s. for not significant, \**p*<0.05, \*\**p*<0.01, \*\*\**p*<0.001) after Benjamini-Hochberg correction for multiple-comparison testing.

**Supplementary Figure 9.**
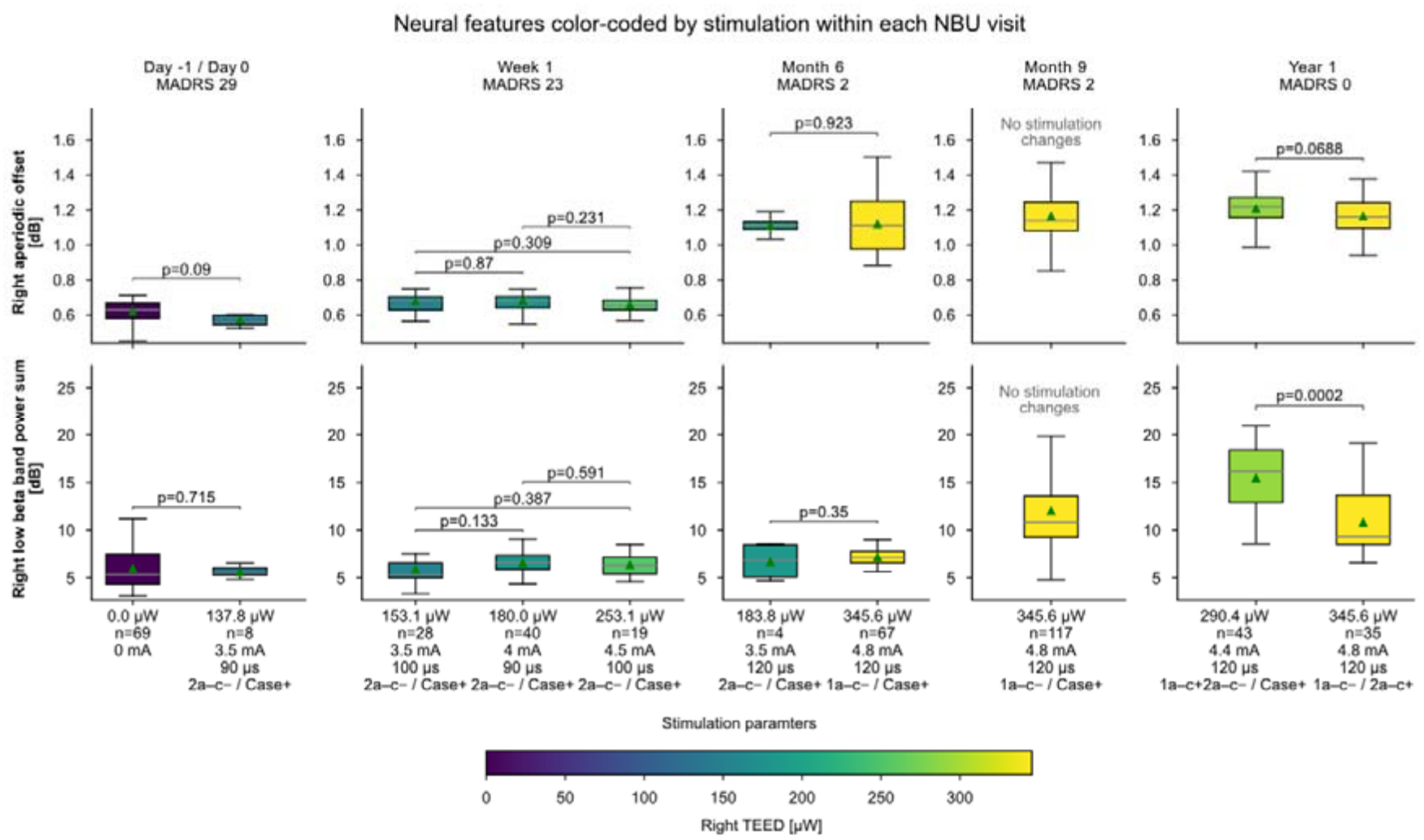
Neural feature comparison for different stimulation settings within NBU visits. Feature changes are displayed for right low beta power sum (top) and right aperiodic offset in the VC (bottom). Boxes are color-coded by total electrical energy delivered (TEED). Boxplots summarize the following distributions: The center line of the box indicates the median, the green triangle the mean, and the bottom and top edges of the box indicate the 25th and 75th percentiles, respectively. The top black line shows statistical comparison using two-sided permutation testing (n.s. for not significant, \**p*<0.05, \*\**p*<0.01, \*\*\**p*<0.001).

**Supplementary Figure 10.**
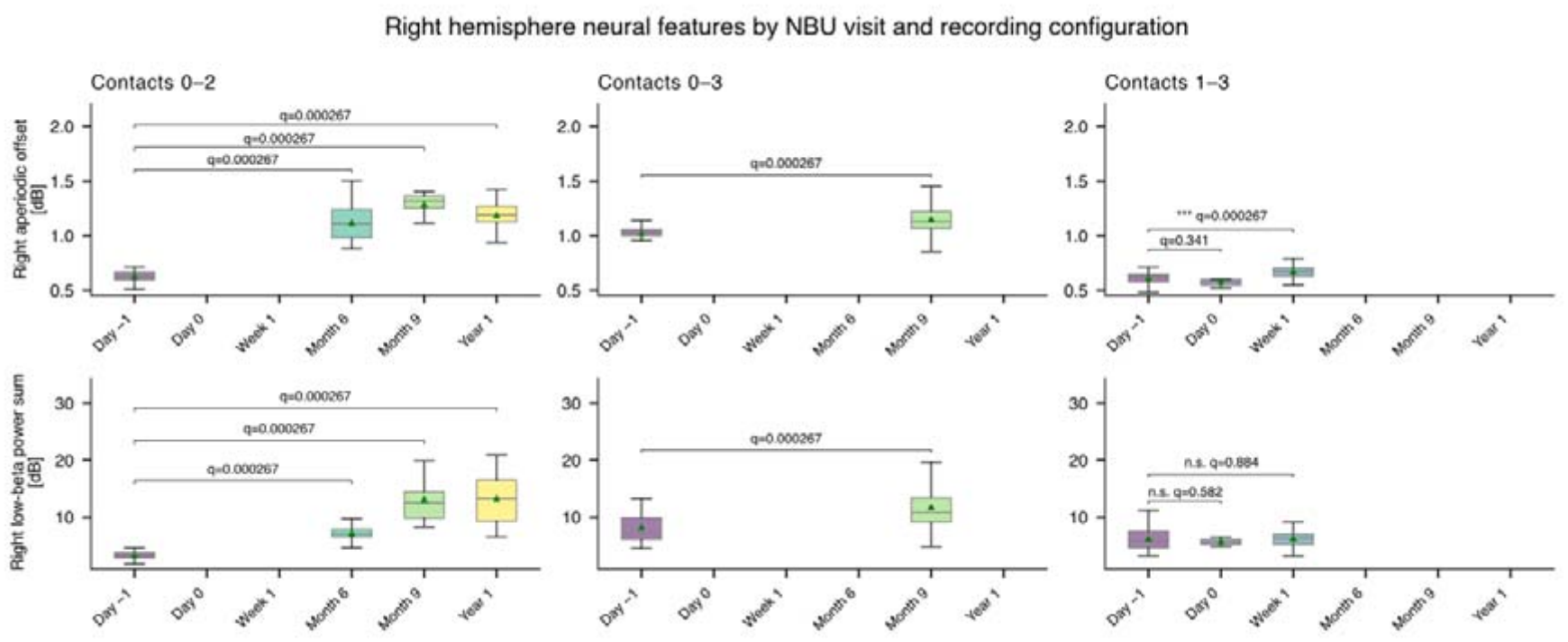
Neural feature comparison for different recording configurations. Feature changes are displayed for right VC aperiodic offset (top) and low beta power sum (bottom) for bipolar recording contacts 0-2, 0-3 and 1-3. Boxplots summarize the following distributions: The center line of the box indicates the median, the green triangle the mean, and the bottom and top edges of the box indicate the 25th and 75th percentiles, respectively. The top black line shows statistical comparison using two-sided permutation testing corrected for false discovery rate using the Benjamini-Hochberg method.

**Supplementary Figure 11.**
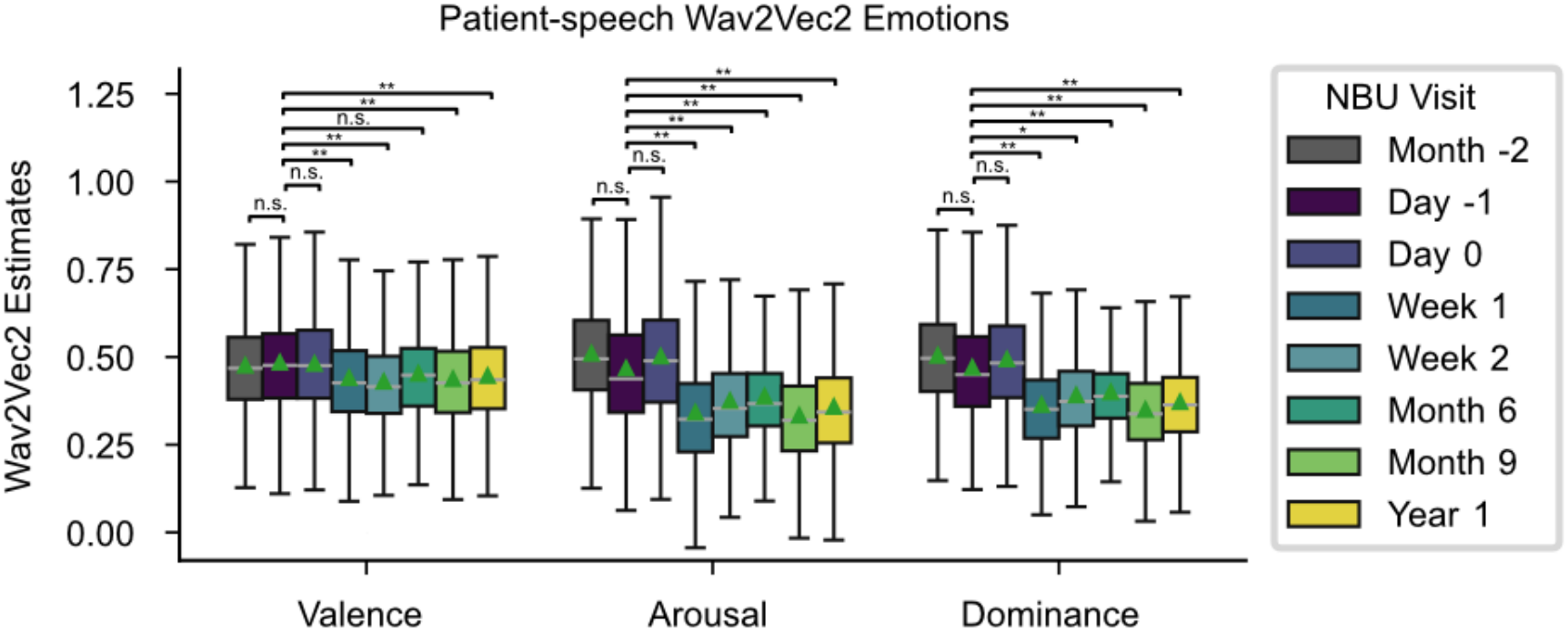
Comparison of valence, arousal, and dominance in patient speech. Estimates were obtained from a Wav2Vec2 emotion decoding model (Wagner et al., 2023). All boxplots summarize the following distributions: The center line of the box indicates the median, the green triangle the mean, and the bottom and top edges of the box indicate the 25th and 75th percentiles, respectively. The top black line shows statistically significant differences compared to the baseline visit (Day −1) using two-sided permutation testing (n.s. for not significant, \**p*<0.05, \*\**p*<0.01, \*\*\**p*<0.001) after Bonferroni correction for multiple-comparison testing.

**Supplementary Figure 12.**
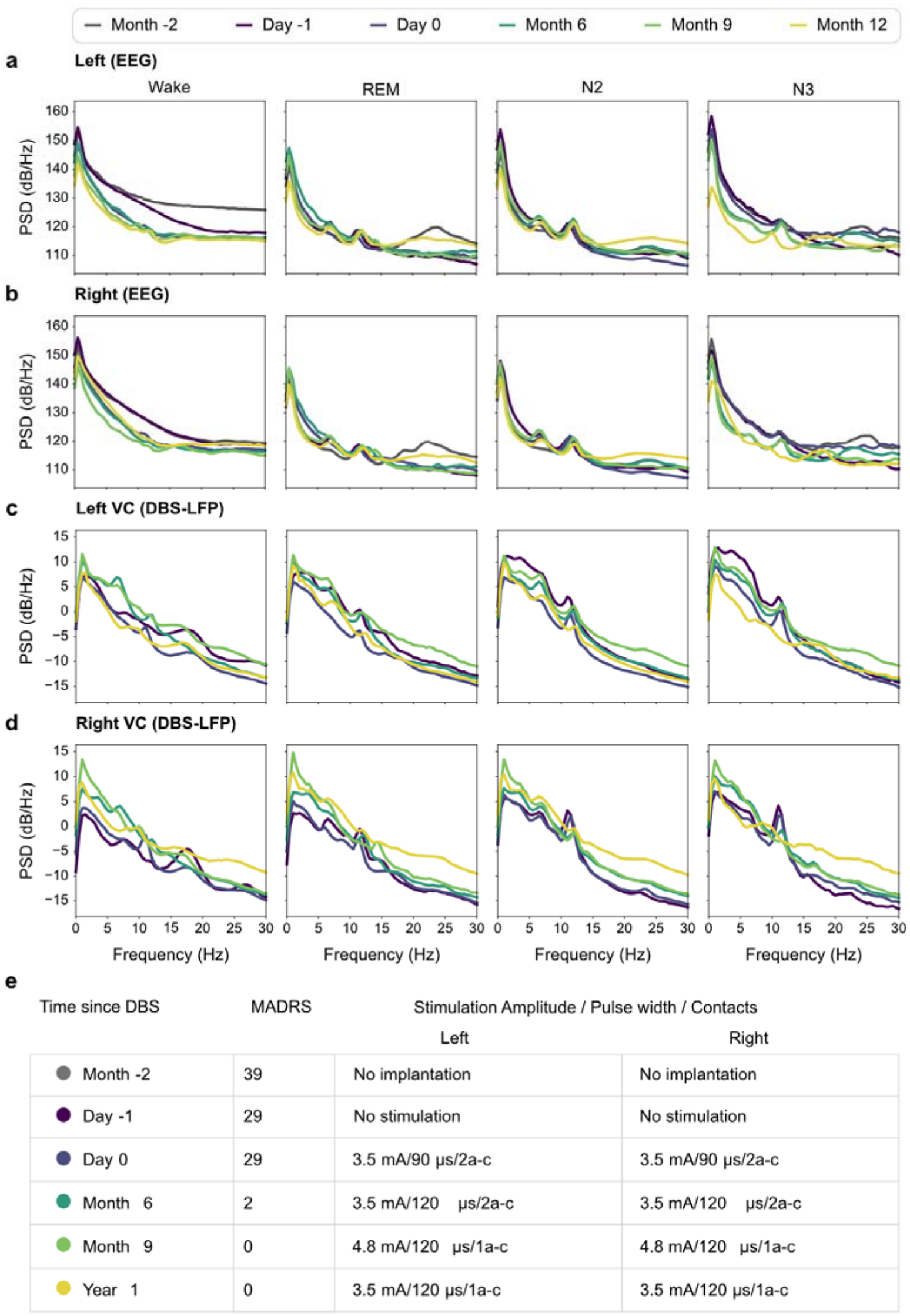
Frontal EEG and DBS-LFP sleep-stage averages within the NBU. NBU visits are color-coded, separated for EEG (a) left and (b) right and DBS-LFP VC (c) left and (d) right. (e) Nighttime stimulation parameters are displayed, separated per NBU visit.

**Supplementary Figure 13.**
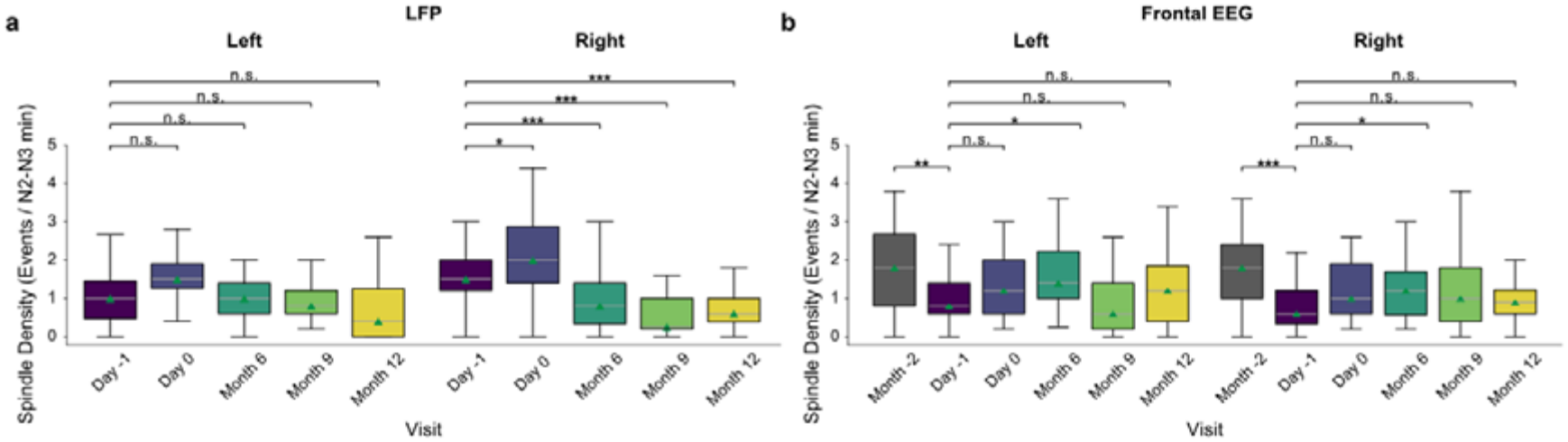
DBS-LFP and Frontal EEG sleep spindle density across NBU visits. Longitudinal shifts in spindle density are displayed for (a) left and right DBS-LFP VC recordings and (b) frontal EEG across NBU visits. The boxplots summarize the following distributions: The center line of the box indicates the median, the green triangle the mean, and the bottom and top edges of the box indicate the 25th and 75th percentiles, respectively. The top black line shows statistically significant differences compared to the baseline conditions (Day −1) after two-sided permutation testing corrected for multiple comparison testing using the Benjamini–Hochberg method (n.s. for not significant, \**p*<0.05, \*\**p*<0.01, \*\*\**p*<0.001).

**Supplementary Figure 14.**
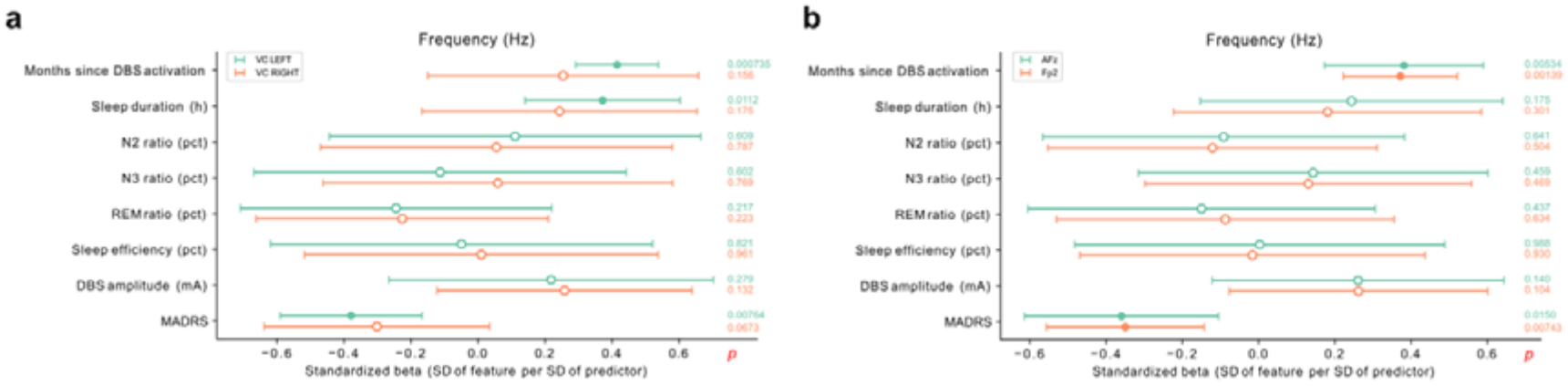
Predictors of sleep spindle center frequency in ventral capsule and scalp EEG recordings. Points show standardized regression coefficients for the (a) DBS VC left and right recordings and (b) EEG AFz and Fp2 recordings. Each coefficient represents the estimated change in spindle center frequency, in standard deviations, associated with a one-standard-deviation increase in the predictor. For each recording contact, points show standardized regression coefficients for the association between spindle center frequency and each predictor: time since DBS activation, Montgomery–Åsberg Depression Rating Scale (MADRS) score, total sleep duration, percentages of sleep spent in N2, N3, and REM, sleep efficiency, and DBS amplitude. Horizontal bars indicate uncertainty around each estimate. Filled circles indicate significance, based on p values adjusted for false discovery rate (FDR) across tests using the Benjamini-Hochberg method.

## Competing interests

S.A.S. has been a consultant for Boston Scientific, Zimmer Biomet, Koh Young, Sensoria Therapeutics, Varian Medical Systems, Abbott and Neuropace and is co-founder of Motif Neurotech. W.K.G. receives royalties from Nview, LLC and OCDscales, LLC. E.A.S. receives direct funding from the International OCD Foundation as well as MHNTI for providing trainings on treating obsessive-compulsive disorder with psychotherapy. Furthermore, Dr. Storch co-founded Rethinking Behavioral Health which provides training and consultation in the treatment of obsessive-compulsive disorder and related conditions. He was a consultant for Brainsway and Biohaven Pharmaceuticals in the past 36 months. He owns stock options less than $5000 in NView (for distribution of the Y-BOCS and CY-BOCS) and receives royalties from OCD Scales LLC (for distribution of the Y-BOCS and CY-BOCS). He receives book royalties from Elsevier, Wiley, Oxford, American Psychological Association, Guildford, Springer, Routledge, and Jessica Kingsley.

## Acknowledgements

This research was supported by the National Institutes of Health (NIH) NINDS BRAIN Initiative UH3NS136631, NIH National Institute of Mental Health grant R01MH139889 (N.R.P.), the McNair Foundation (S.A.S., N.R.P.), the Gordon and Mary Cain Pediatric Neurology Research Foundation (S.A.S.) and Brain and Behavior Research Foundation Young Investigator Award (N.R.P.). We further thank Quirine van Engen, PhD, for discussions and guidance on aperiodic component characterization of neural power spectra.

## Notes

### Clinical Trial

NCT06599099

### Author Declarations

The participant provided written informed consent before enrollment, and the study was approved by the Baylor College of Medicine Institutional Review Board (H-53761) and conducted under a U.S. Food and Drug Administration Investigational Device Exemption (IDE G240035).

